# CRESCENT estimates condition specific risks of first recorded long term conditions

**DOI:** 10.64898/2026.12.08.26369926

**Authors:** Daniel S Asfaw, Tahmina Zebin, Mizanur Khondoker, Oyebayo Ridwan Olaniran, Soumya Subhra Paria, Alex Lewin, Ailsa Welch, Elena Kulinskaya, Chris Fox, Alexander J MacGregor, Min Hane Aung

## Abstract

CRESCENT is a neural network that estimates absolute risks of a first recorded primary-care diagnosis for 58 long-term conditions before death, using time-dependent, condition-specific weights on previous events. It was trained on 161,020 UK Biobank participants and compared with eight models in 45,968 participants from held-out assessment centres. Analyses began six months after recruitment, in people alive, under follow-up and without a previous diagnosis of the outcome. Diagnoses after a first malignancy were excluded. CRESCENT and CRESCENT-PT, a locally pretrained version, had macro AUROCs of 0.78 at two and five years, five-year competing-risk concordance of 0.77, and scaled integrated Brier skill of 2.4% and 2.5%, respectively. Although penalised Cox had lower integrated grouped calibration error (0.0016 vs 0.0019), the difference was not significant after adjustment. Removing event history from diagnosis rates reduced CRESCENT’s five-year macro AUROC from 0.780 to 0.649. Independent validation is needed before clinical use in primary care.

## Introduction

Multiple long-term conditions (MLTCs), defined as the presence of two or more long-term conditions (LTCs), had a pooled prevalence of 37.2% among adults in a meta-analysis of community-based studies from 54 countries^1^. The pattern of co-occurring and sequential LTCs differs between patients^2^, and the prognostic value of a prior diagnosis may vary by target condition and time since recording^3^. Primary-care electronic health records (EHRs) contain longitudinal information on diagnostic events recorded over multiple visits and can be used for prediction. Clinical risk scores illustrate outcome-specific prediction. QRISK3^4^, QDiabetes^5^ and QCancer-10 year^6^ estimate cardiovascular disease risk, type 2 diabetes risk and the 10-year risks of several common cancers, respectively. Multistate models capture transitions among combinations of conditions and from those combinations to death^7^. For instance, Chen et al.^8^ used English primary-care data to model transitions among 32 combinations of five chronic conditions, with death as an additional state. When every possible combination defines a separate state, each additional LTC doubles the number of morbidity states, making this approach difficult to scale.

In recent years, sequence models have been proposed to leverage longitudinal patient records to predict outcomes across multiple conditions and time horizons. Published evaluations of these models vary in the predicted outcomes and the way that death is handled. Delphi-2M incorporates the possibility of death as a next event and compares simulated and empirical cumulative incidence for selected conditions and death^3^. MOTOR, which uses time-to-event pretraining, was originally evaluated with censoring of follow-up at death^9^. In its external evaluation, RisQ, which queries a common patient representation by condition and prediction horizon, also censored at death^10^.

Several LTCs may be newly recorded in the same patient during follow-up. Death precludes subsequent diagnoses and therefore competes with each outcome. Treating death as ordinary censoring when estimating absolute risk can overestimate cumulative incidence^7^. We assessed how accurately one model could estimate separate absolute risks for multiple LTCs while accounting for competing death. We also compared its performance with that of statistical and neural models evaluated on the same prediction task.

To address these questions, we developed the Competing-Risk Event-Sequence network for Condition-specific Estimation of Newly recorded diagnoses over Time (CRESCENT) using linked UK Biobank data to estimate the absolute risk of a first recorded primary-care diagnosis before death for each of 58 fitted LTCs from 60 prespecified conditions. The model can generate predictions for participants with zero, one or multiple previously recorded LTCs. A shared Transformer encodes the patient history. Condition-specific cross-attention weights past events by the target condition and the time since each event was recorded. A gated self-attention module allows information sharing between condition representations. The condition-specific rates of diagnosis, combined with a shared patient-specific mortality rate, are used to estimate cumulative incidence. We fixed the predictors at recruitment and started follow-up for each outcome six months later among participants who were alive, under observation and had no prior record of the target condition.

We evaluated CRESCENT among participants from assessment centres held out from training and validation. We compared it with eight comparator implementations evaluated using common outcome definitions, risk sets and prediction horizons. These included CRESCENT-PT (locally pretrained CRESCENT), adaptations of Dynamic-DeepHit^11^ and SurvTRACE^12^, and separately fitted statistical and tree-based models. We report discrimination, calibration and overall prediction error (including the integrated Brier score). In ablation studies, we examined the contributions of event history, condition-specific attention and event timing. We also examined how fitted predictions changed after removing prior diagnoses, narrowing the look-back window or varying baseline predictor values.

## Results

### Population, prior conditions and follow-up

All 229,950 study participants with linked primary-care data were used in the study (161,020 in the training set, 22,962 in the validation set and 45,968 in the test set) from 14, six and seven centre IDs, respectively. Mean (SD) age at recruitment was 57.0 (8.1) years. A total of 125,700 (54.7%) participants were identified as female, and 218,219 (94.9%) as White (Table 1 and Supplementary Table S1). Out of the 60 prespecified conditions, 58 were present in at least 100 participants in the training set, and so modelled.

**Table 1.** Characteristics of the analytic cohort at the prediction index (N = 229,950).

| **Characteristic** | **Overall cohort (N = 229,950)** |
|---|---|
| *Participants* |  |
| Participants, N | 229,950 |
| *Characteristics recorded at the prediction index (recruitment)* |  |
| Age at recruitment, years, mean (SD) | 57.0 (8.1) |
| Age at recruitment not available, n (%) | 0 (0.0%) |
| Sex, n (%) |  |
| Female | 125,700 (54.7%) |
| Male | 104,250 (45.3%) |
| Unknown / not available | 0 (0.0%) |
| Ethnicity, n (%) |  |
| White | 218,219 (94.9%) |
| Mixed | 432 (0.2%) |
| Asian or Asian British | 5,035 (2.2%) |
| Black or Black British | 2,906 (1.3%) |
| Chinese | 598 (0.3%) |
| Other ethnic group | 1,683 (0.7%) |
| Unknown / not available | 1,077 (0.5%) |
| Townsend deprivation index, median [IQR] among observed | −2.1 [−3.6, 0.5] |
| Townsend deprivation index not observed, n (%) | 343 (0.1%) |
| *Baseline predictor records* |  |
| BMI category, n (%) |  |
| Underweight | 1,124 (0.5%) |
| Normal weight | 72,496 (31.5%) |
| Overweight | 97,357 (42.3%) |
| Obese | 57,568 (25.0%) |
| Not available | 1,405 (0.6%) |
| Smoking status, n (%) |  |
| Never | 125,669 (54.7%) |
| Previous | 78,901 (34.3%) |
| Current | 24,168 (10.5%) |
| Not available | 1,212 (0.5%) |
| Alcohol-intake frequency, n (%) |  |
| Daily or almost daily | 45,149 (19.6%) |
| Three or four times a week | 52,866 (23.0%) |
| Once or twice a week | 60,351 (26.2%) |
| One to three times a month | 25,911 (11.3%) |
| Special occasions only | 26,212 (11.4%) |
| Never | 18,884 (8.2%) |
| Not available | 577 (0.3%) |
| C-reactive protein, mg/L (capped at 10), median [IQR] | 1.34 [0.66, 2.78] |
| C-reactive protein not available, n (%) | 14,145 (6.2%) |
| At least one baseline predictor record, n (%) | 229,807 (99.9%) |
| *Adult diagnosis history at the prediction index* |  |
| Adult diagnoses at or before recruitment, median [IQR] | 1 [0, 3] |
| Adult diagnosis burden, n (%) |  |
| 0 | 61,126 (26.6%) |
| 1 | 54,522 (23.7%) |
| 2 | 43,135 (18.8%) |
| 3 or more | 71,167 (30.9%) |
| Neither observed adult diagnosis nor baseline predictor record, n (%) | 39 (0.0%) |
| *Diagnosis and predictor-event counts* |  |
| All analysis-eligible predictor-event records, n | 1,347,946 |
| Adult diagnosis predictor events, n (% of all records) | 445,485 (33.0%) |
| All observed adult target-condition diagnoses, n | 725,447 |
| Recorded on or before recruitment, n (%) | 447,285 (61.7%) |
| Recorded after recruitment, n (%) | 278,162 (38.3%) |
| *Follow-up and outcomes from the prediction index* |  |
| Potential follow-up, years, reverse Kaplan–Meier median (95% CI) | 7.5 (7.4, 7.5) |
| Descriptive observed follow-up through 120 months, median [IQR] | 7.4 [6.7, 8.3] |
| At least 36 months follow-up, n (%) | 228,435 (99.3%) |
| At least 72 months follow-up, n (%) | 216,776 (94.3%) |
| All-cause death within 120 months, n (%) | 6,323 (2.7%) |
| At least one incident target condition after the six-month lead period and within 126 months of recruitment, n (%) | 136,973 (59.6%) |

Values are n (%) unless otherwise stated; percentages use the full column denominator. Characteristics and diagnosis history are reported at the prediction index, defined as the recruitment assessment (Methods). Missingness is reported before model preprocessing: Townsend deprivation was imputed using the training-partition median, whereas missing values in the other predictor domains were handled as described in Methods. CRP availability is reported before model preprocessing. The targets were the 60 non-death LTCs in the InflAIM framework. Linked death registrations defined the terminal competing event. A condition recorded by the end of the six-month lead period excluded the participant from that condition’s risk set; only records available at recruitment supplied predictors. Predictor-event records comprise adult diagnoses and other recorded pre-landmark events. Potential follow-up is the reverse Kaplan–Meier median with a Brookmeyer–Crowley 95% confidence interval. Descriptive observed follow-up and death counts in this table are capped at 120 months from recruitment, whereas the prediction analysis allows follow-up to 126 months (Methods). The final row counts participants with a first recorded target-condition diagnosis after the six-month lead period and within 126 months of recruitment. Cohort characteristics by partition are in Supplementary Table S1; diagnosis and predictor-event counts are in Supplementary Table S2.

At recruitment, the median (IQR) number of prior diagnoses was one (0–3). In total, 61,126 (26.6%) participants had no prior diagnoses and 71,167 (30.9%) had three or more (Table 1). The prepared set of predictor histories was composed of 1,347,946 events of which 445,485 (33.0%) were diagnosis records and 902,461 were lifestyle and C-reactive protein (CRP) records. Overall, 229,807 (99.9%) participants had a baseline predictor event (Table 1 and Supplementary Table S2). We retained the 39 participants with neither a recorded adult diagnosis nor a baseline predictor event. Eligibility was assessed separately for each outcome at six months.

Reverse Kaplan–Meier analysis suggested the median (95% CI) potential follow-up length as 7.5 years (7.4–7.5). The median (IQR) observed follow-up, given that follow-up was truncated at 120 months, was 7.4 years (6.7–8.3) and 6,323 (2.7%) participants had died. A total of 216,776 (94.3%) participants had follow-up data available at a minimum of 72 months, so five-year outcomes could be evaluated for the vast majority of the cohort. Within primary-care data, 725,447 first occurrences of the target conditions in adulthood were recorded, 447,285 (61.7%) having occurred at or before recruitment and 278,162 (38.3%) occurring afterwards, of which 20,542 were within the six months before follow-up entry (Supplementary Table S2). A total of 136,973 (59.6%) participants had a new occurrence of a target condition recorded between month 6 and month 126 (Table 1). The 20 target conditions illustrated in Figure 2 had five-year occurrence counts in the test set ranging from 22 to 3,391. In the test set, 45,950 participants entered the mortality risk set at month 6. Given that primary-care data coverage ended in 2016–2017, all 967 test set participants with known ten-year vital status had died, meaning that no participant was observed alive to the end of this prediction horizon.

**Fig. 1.**
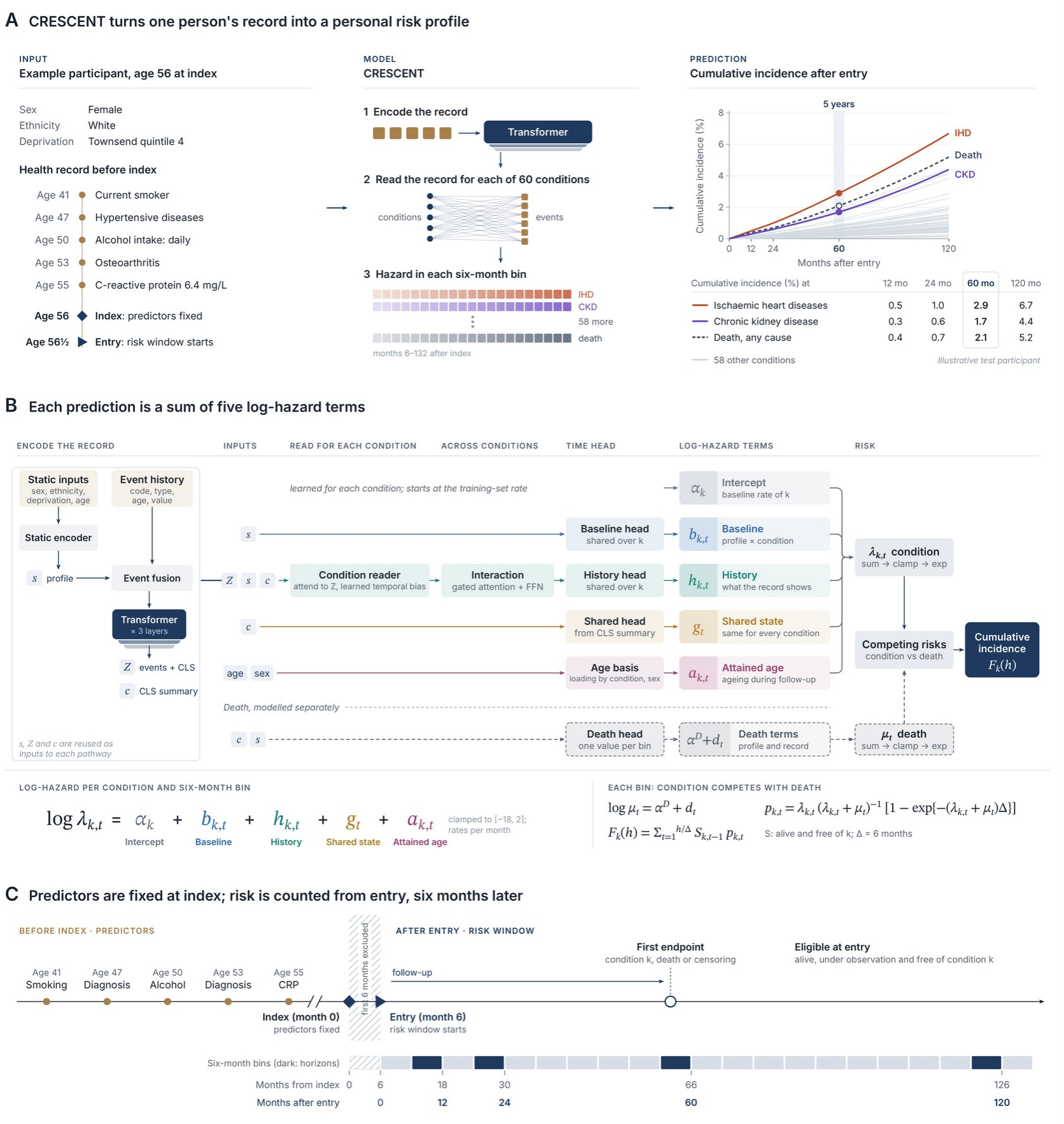
From a single health record, we infer a competing-risk profile. (A) For an illustrative 56-year-old female participant, the model predicts 5-year risks after entry of 2.9% for ischaemic heart diseases, 1.7% for chronic kidney disease, and 2.1% for death; the diagram shows the 60-condition set-up, with the final model fitted to 58 conditions. (B) Each condition log-hazard is built from an intercept, static baseline, history, shared-state, and attained-age terms. The shared-state term enters with unit weight across all conditions, and the resulting condition and death hazards are combined to generate cumulative incidence predictions. (C) Model predictors are fixed at recruitment, with participants entering the risk set at 6 months if alive, under follow-up, and without a previous record of the target condition. Predictions at 12, 24, 60, and 120 months after entry correspond to 18, 30, 66, and 126 months from recruitment. CKD, chronic kidney disease; CLS, classification token; CRP, C-reactive protein; IHD, ischaemic heart diseases.

**Fig. 2.**
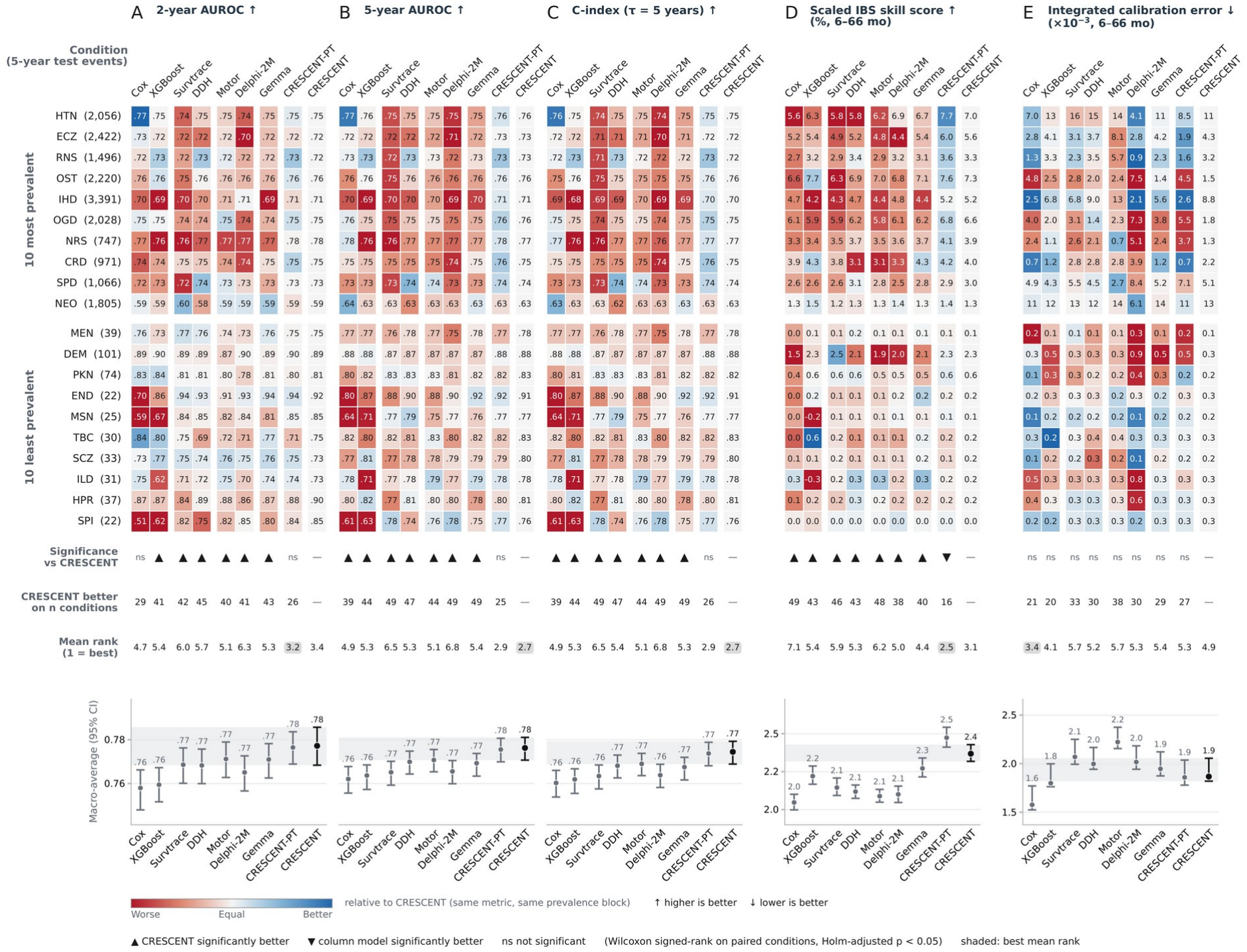
Held-out test set performance comparison. Heatmaps illustrate the performance of CRESCENT and eight comparator models (including locally pretrained CRESCENT-PT) across ten common and ten less prevalent conditions (five-year test event counts shown in parentheses). (A) Two-year AUROC. (B) Five-year AUROC. (C) Five-year competing-risk concordance. (D) Scaled integrated Brier score (IBS) skill (%). (E) Integrated grouped calibration error (×10⁻³). Panels D and E are integrated over the first 60 months after entry (recruitment months 6–66). Each heatmap is divided into two blocks by condition prevalence, with blue and red cells indicating better performance for the column model and CRESCENT, respectively. Below each heatmap, upward and downward triangles indicate that CRESCENT or the column model, respectively, is statistically significantly better across evaluable conditions (paired Wilcoxon signed-rank test, Holm-adjusted p < 0.05 within each metric), followed by the number of conditions for which CRESCENT performed better; grey shading marks the best mean rank (1 = best) for each metric. The lower plots show macro-averaged estimates across evaluable conditions with 95% participant-level bootstrap confidence intervals. The y-axes are rescaled and truncated separately for each panel to make differences visible, as absolute differences between models are small (for example, macro AUROC ranges from 0.76 to 0.78). The grey shaded band indicates the 95% confidence interval for CRESCENT.

### Model comparison

CRESCENT and CRESCENT-PT reached the highest macro-averaged areas under the receiver operating characteristic curve (AUROCs) of 0.78 at two and five years, compared with 0.76–0.77 for the remaining seven models (Fig. 2A, B). Five-year competing-risk concordance values were 0.77 for CRESCENT and CRESCENT-PT, and 0.76–0.77 for the others (Fig. 2C). The mean two-year ranking of CRESCENT-PT was best (3.2), followed by CRESCENT (3.4), with the others ranging from 4.7 to 6.3. In paired comparisons across the 55 evaluable conditions, CRESCENT had a higher two-year AUROC than XGBoost, Survtrace, DDH (the Dynamic-DeepHit adaptation), Motor, Delphi-2M and Gemma for between 40–45 conditions each, although the differences from penalised Cox (29 conditions) and CRESCENT-PT (26 conditions) were not statistically significant (Fig. 2A). CRESCENT was best at five years for both the AUROCs and competing-risk concordance, attaining mean rankings of 2.7 for each, compared with 2.9 for CRESCENT-PT and 4.9–6.8 for the other models. With Holm adjustment, CRESCENT was significantly superior to all seven comparison models for the five-year AUROCs and competing-risk concordance, with 39–49 conditions for which it was superior, and was not significantly different from CRESCENT-PT (Fig. 2B, C).

In general, the benefit of using CRESCENT or CRESCENT-PT over penalised Cox depended on disease prevalence; there was at most a 0.01 difference in five-year AUROC between the methods for the ten most prevalent conditions, with 747–3,391 five-year cases in Figure 2B. In several conditions with 22–101 five-year cases among the ten least prevalent conditions, CRESCENT outperformed penalised Cox, including endometriosis (0.91 vs 0.80; 22 cases), multiple sclerosis and optic neuritis (0.77 vs 0.64; 25 cases) and other spirochaetal infections (0.76 vs 0.61; 22 cases). It is worth noting that these estimates of discrimination were based on very few events and so were not precise.

Over 6–66 months, CRESCENT achieved a macro scaled integrated Brier skill of 2.4% (mean rank 3.1) and CRESCENT-PT achieved 2.5% (mean rank 2.5; Fig. 2D); the remaining models had scores between 2.0% (Cox) and 2.3% (Gemma). CRESCENT had a significantly larger integrated Brier skill than each of the other seven methods (higher on 38–49 conditions). CRESCENT-PT had a significantly larger integrated Brier skill than CRESCENT, which was higher on only 16 conditions. As expected, integrated Brier skill was largest for conditions with many events, with values of 7.3%, 7.0% and 6.6% for osteoarthritis (OST), hypertensive diseases (HTN) and diseases of the oesophagus, stomach and duodenum (OGD), respectively, with CRESCENT (versus 7.6%, 7.7% and 6.8% respectively for CRESCENT-PT).

Penalised Cox had the lowest macro integrated grouped calibration error (1.6 × 10⁻³; mean rank 3.4), followed by XGBoost (1.8 × 10⁻³; mean rank 4.1). CRESCENT, CRESCENT-PT and Gemma each had a calibration error of 1.9 × 10⁻³ (mean ranks 4.9, 5.3 and 5.4) and the remaining neural models had errors of 2.0–2.2 × 10⁻³ (Fig. 2E). The difference in integrated calibration error between CRESCENT and each of the other methods was not significant after the Holm adjustment. However, CRESCENT had a lower calibration error than Cox over 21 conditions and lower than other neural models over 27–38 conditions.

### Discrimination and calibration by condition, sex, age and horizon

For the ten conditions shown in Figure 3F, the two-year AUROC varied from a high of 0.90 for dementia to a low of 0.71 for ischaemic heart diseases, with 0.82 for diabetes, 0.81 for cerebrovascular disease, 0.80 for chronic kidney disease, 0.79 for inflammatory polyarthropathies, 0.78 for mood disorders, 0.75 for hypertensive diseases and chronic lower respiratory diseases and 0.72 for dermatitis and eczema. The neoplasms had the weakest discrimination and the two-year AUROC of one neoplasm outcome in women was <0.50 (Fig. 3B). For the neoplasm outcome shown in Figure 2 (NEO), all nine methods had a two-year AUROC of 0.58–0.60 and five-year AUROC of 0.63–0.64. Across all 58 conditions, CRESCENT outperformed the adapted Delphi-2M method for 45 conditions and was outperformed for 13 conditions (Fig. 3H).

**Fig. 3.**
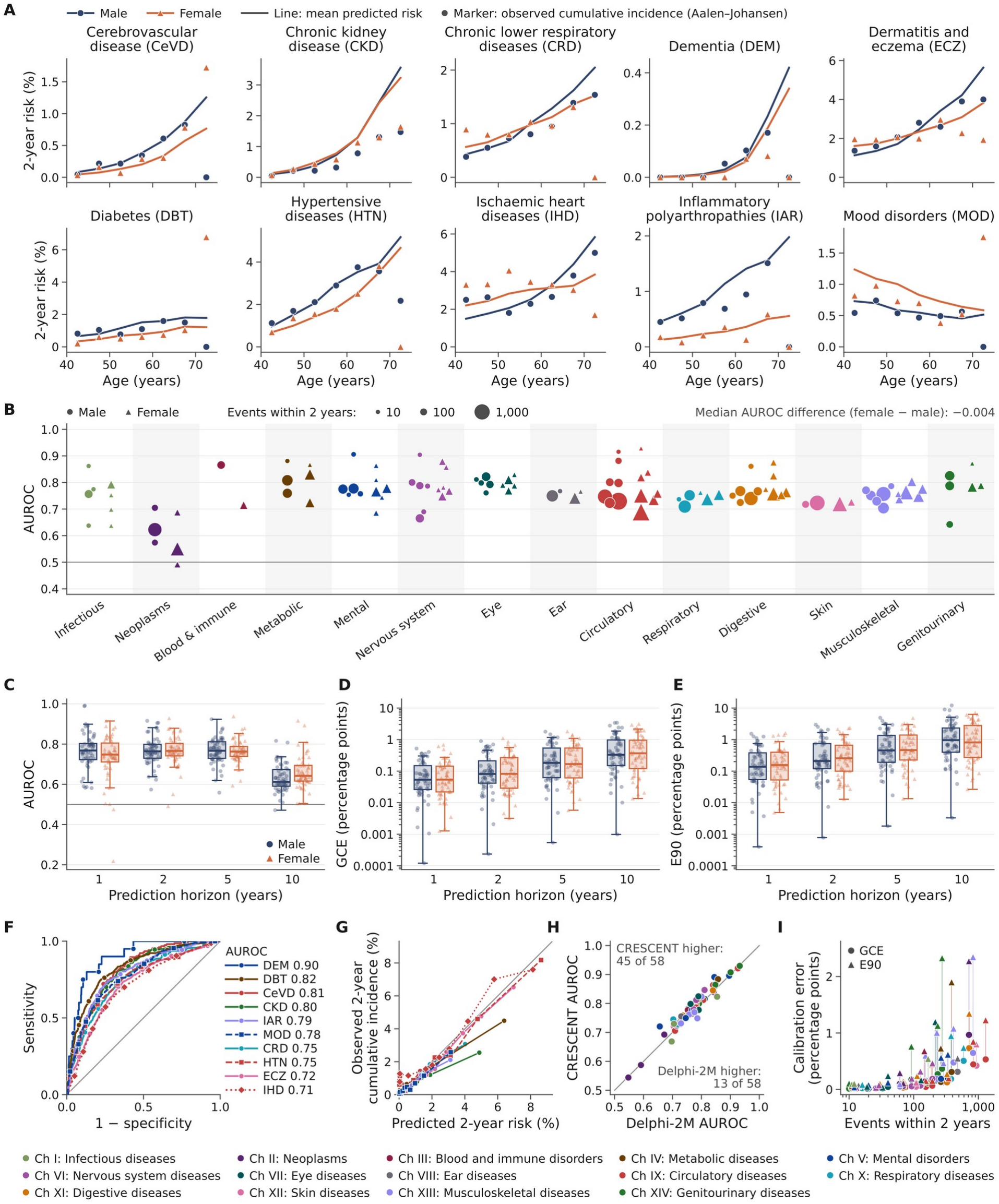
Calibration and discrimination by condition, sex, and prediction horizon. (A) Relationship between mean predicted two-year risk (lines) and observed Aalen–Johansen cumulative incidence (markers), by recruitment age and recorded sex, for ten selected conditions. (B) Two-year AUROC by ICD-10 chapter (colour-coded) and sex, with point area proportional to the observed two-year event count (conditions with <10 events are drawn at the size for 10). (C–E) Condition-level distributions of AUROC, grouped calibration error (GCE), and 90th percentile absolute calibration error (E90) stratified by sex at 1, 2, 5, and 10 years. (F) Two-year receiver operating characteristic curves for the ten selected conditions. (G) Mean predicted versus observed two-year cumulative incidence by risk group. (H) Two-year AUROC comparing CRESCENT against adapted Delphi-2M across all 58 fitted conditions. (I) GCE and E90 plotted against observed two-year event counts. GCE and E90 are reported in percentage points. Panel H shows all 58 fitted conditions, including those below the 10-event reporting threshold (Methods); panel I omits conditions with <10 two-year events. Estimates for the oldest age band in panel A reflect small sample sizes among participants recruited at age 70 years or older, and exploratory 10-year estimates in panels C–E are based on limited follow-up and should be interpreted with caution.

The median difference in the two-year AUROC between women and men was −0.004 (Fig. 3B). For both sexes, AUROC was similar for the one-, two- and five-year horizons and smaller for the exploratory horizon of ten years (Fig. 3C). In both sexes, the grouped calibration error (GCE) and the 90th percentile of absolute calibration error (E90) increased with the prediction horizon (Fig. 3D, E).

For the two-year horizon, the predicted risks were mostly consistent with observed risks across most of the risk groups (Fig. 3G), although the predicted risks were larger than the observed incidence in the highest-risk groups for chronic kidney disease and diabetes and smaller for hypertensive diseases and ischaemic heart diseases. The calibration errors for the conditions with fewer events were smaller and less variable than those for the common conditions, which reached approximately 1.8 percentage points (Fig. 3I). Finally, the mean predicted two-year risks for cerebrovascular disease, chronic kidney disease, dementia and hypertensive diseases increased with age at recruitment, whereas the mean predicted risk for mood disorders decreased with age. In the oldest age groups, where relatively few participants were included, the predicted risks were least consistent with the observed incidence (Fig. 3A).

### Effect of model parts

We compared the reference model (M1) with six variants, each trained with three random seeds (Methods): P1 removed event history from the diagnosis rates, and P2 also removed it from the mortality rate; T1xR3 removed the ages of past events and the time elapsed since them; R1 used a single history query shared by all conditions; A1 dropped the direct attained-age term; and V1 replaced the CRP spline with a linear term. Averaged across three random seeds, M1 yielded macro AUROCs of 0.781 (95% confidence interval 0.770–0.788) at two years and 0.780 (0.773–0.784) at five years, as well as a five-year concordance of 0.778 (0.771–0.782) (Table 2a). Over 6–66 months and all 58 conditions, the raw integrated Brier score (IBS) was 0.01345 (0.01331–0.01359), the integrated negative Bernoulli log-likelihood (NBLL) was 0.05996 (0.05934–0.06050), and the integrated absolute calibration-in-the-large (CIL) error was 0.00173 (0.00168–0.00191) (Table 2a). The inverse probability of censoring weighted (IPCW) Brier scores at two and five years were 0.00512 (0.00503–0.00521) and 0.01276 (0.01259–0.01291) (Table 2b), the macro areas under the precision–recall curve (AUPRCs) at two and five years were 0.018 (0.018–0.020) and 0.043 (0.043–0.046), and the scaled IBS skill was 0.023 (0.005–0.024) (Table 2c).

**Table 2.**
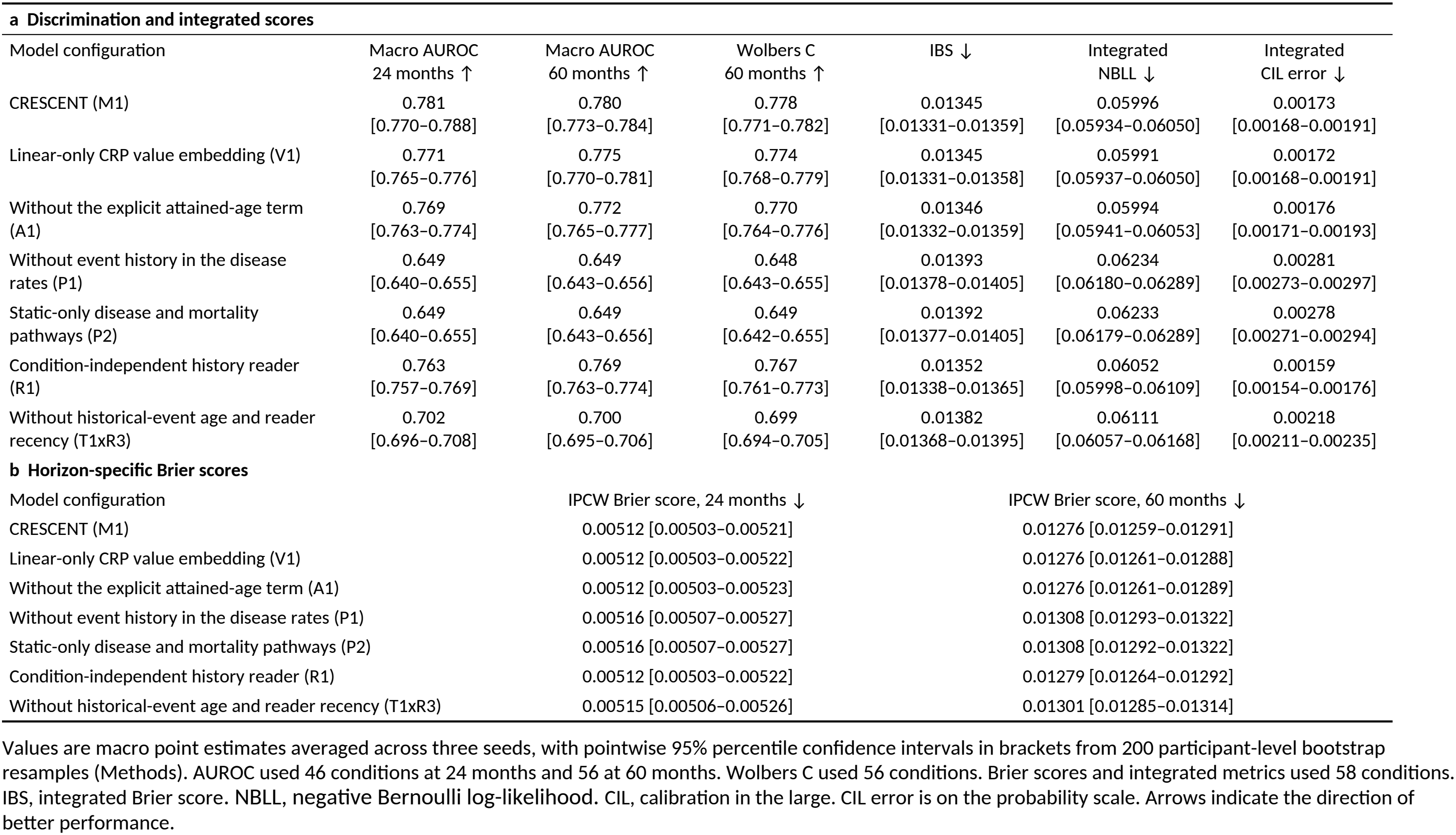
Held-out test performance in the core architecture ablation study.

| **a Discrimination and integrated scores** |  |  |  |  |  |  |
| Model configuration | Macro AUROC<br>24 months ↑ | Macro AUROC<br>60 months ↑ | Wolbers C<br>60 months ↑ | IBS ↓ | Integrated<br>NBLL ↓ | Integrated<br>CIL error ↓ |
|---|---|---|---|---|---|---|
| CRESCENT (M1) | 0.781<br>[0.770–0.788] | 0.780<br>[0.773–0.784] | 0.778<br>[0.771–0.782] | 0.01345<br>[0.01331–0.01359] | 0.05996<br>[0.05934–0.06050] | 0.00173<br>[0.00168–0.00191] |
| Linear-only CRP value embedding (V1) | 0.771<br>[0.765–0.776] | 0.775<br>[0.770–0.781] | 0.774<br>[0.768–0.779] | 0.01345<br>[0.01331–0.01358] | 0.05991<br>[0.05937–0.06050] | 0.00172<br>[0.00168–0.00191] |
| Without the explicit attained-age term (A1) | 0.769<br>[0.763–0.774] | 0.772<br>[0.765–0.777] | 0.770<br>[0.764–0.776] | 0.01346<br>[0.01332–0.01359] | 0.05994<br>[0.05941–0.06053] | 0.00176<br>[0.00171–0.00193] |
| Without event history in the disease rates (P1) | 0.649<br>[0.640–0.655] | 0.649<br>[0.643–0.656] | 0.648<br>[0.643–0.655] | 0.01393<br>[0.01378–0.01405] | 0.06234<br>[0.06180–0.06289] | 0.00281<br>[0.00273–0.00297] |
| Static-only disease and mortality pathways (P2) | 0.649<br>[0.640–0.655] | 0.649<br>[0.643–0.656] | 0.649<br>[0.642–0.655] | 0.01392<br>[0.01377–0.01405] | 0.06233<br>[0.06179–0.06289] | 0.00278<br>[0.00271–0.00294] |
| Condition-independent history reader (R1) | 0.763<br>[0.757–0.769] | 0.769<br>[0.763–0.774] | 0.767<br>[0.761–0.773] | 0.01352<br>[0.01338–0.01365] | 0.06052<br>[0.05998–0.06109] | 0.00159<br>[0.00154–0.00176] |
| Without historical-event age and reader recency (T1xR3) | 0.702<br>[0.696–0.708] | 0.700<br>[0.695–0.706] | 0.699<br>[0.694–0.705] | 0.01382<br>[0.01368–0.01395] | 0.06111<br>[0.06057–0.06168] | 0.00218<br>[0.00211–0.00235] |
| **b Horizon-specific Brier scores** |  |  |  |  |  |  |
| Model configuration |  | IPCW Brier score, 24 months ↓ |  | IPCW Brier score, 60 months ↓ |  |  |
| CRESCENT (M1) |  | 0.00512 [0.00503–0.00521] |  | 0.01276 [0.01259–0.01291] |  |  |
| Linear-only CRP value embedding (V1) |  | 0.00512 [0.00503–0.00522] |  | 0.01276 [0.01261–0.01288] |  |  |
| Without the explicit attained-age term (A1) |  | 0.00512 [0.00503–0.00523] |  | 0.01276 [0.01261–0.01289] |  |  |
| Without event history in the disease rates (P1) |  | 0.00516 [0.00507–0.00527] |  | 0.01308 [0.01293–0.01322] |  |  |
| Static-only disease and mortality pathways (P2) |  | 0.00516 [0.00507–0.00527] |  | 0.01308 [0.01292–0.01322] |  |  |
| Condition-independent history reader (R1) |  | 0.00512 [0.00503–0.00522] |  | 0.01279 [0.01264–0.01292] |  |  |
| Without historical-event age and reader recency (T1xR3) |  | 0.00515 [0.00506–0.00526] |  | 0.01301 [0.01285–0.01314] |  |  |

Values are macro point estimates averaged across three seeds, with pointwise 95% percentile confidence intervals in brackets from 200 participant-level bootstrap resamples (Methods). AUROC used 46 conditions at 24 months and 56 at 60 months. Wolbers C used 56 conditions. Brier scores and integrated metrics used 58 conditions. IBS, integrated Brier score. NBLL, negative Bernoulli log-likelihood. CIL, calibration in the large. CIL error is on the probability scale. Arrows indicate the direction of better performance.

**Table 2c.** Seed-level performance of CRESCENT (M1).

| **Metric** | **Seed 42** | **Seed 101** | **Seed 202** | **Three-seed mean [95% CI]** |
|---|---|---|---|---|
| Macro AUROC, 24 months | 0.779 | 0.779 | 0.783 | 0.781 [0.770–0.788] |
| Macro AUROC, 60 months | 0.780 | 0.779 | 0.781 | 0.780 [0.773–0.784] |
| Macro AUPRC, 24 months | 0.018 | 0.018 | 0.018 | 0.018 [0.018–0.020] |
| Macro AUPRC, 60 months | 0.043 | 0.044 | 0.043 | 0.043 [0.043–0.046] |
| Wolbers C, 60 months | 0.778 | 0.777 | 0.779 | 0.778 [0.771–0.782] |
| Brier score, 24 months | 0.00512 | 0.00512 | 0.00512 | 0.00512 [0.00503–0.00521] |
| Brier score, 60 months | 0.01277 | 0.01276 | 0.01275 | 0.01276 [0.01259–0.01291] |
| Integrated Brier score | 0.01345 | 0.01346 | 0.01345 | 0.01345 [0.01331–0.01359] |
| Scaled integrated Brier score | 0.023 | 0.023 | 0.023 | 0.023 [0.005–0.024] |
| Integrated NBLL | 0.06007 | 0.05965 | 0.06016 | 0.05996 [0.05934–0.06050] |
| Integrated absolute CIL error | 0.00178 | 0.00174 | 0.00167 | 0.00173 [0.00168–0.00191] |

AUPRC, area under the precision–recall curve. IBS, integrated Brier score. NBLL, negative Bernoulli log-likelihood. CIL, calibration in the large. Scaled IBS is shown as a proportion. The lower confidence limit for scaled IBS skill reflects the sensitivity of the 58-condition average to sparse outcomes in bootstrap resamples.

The largest effect of model component elimination came from the event history: both P1 and P2 yielded macro AUROCs of 0.649 at two and five years, a five-year decrement from M1 of 0.131, a five-year IPCW Brier score of 0.01308, and raw IBSs of 0.01393 and 0.01392, integrated NBLLs of 0.06234 and 0.06233, and integrated CIL errors of 0.00281 and 0.00278 (Table 2a). Since P1 and P2 yielded nearly identical results, the main contribution of event history appears to have been to the diagnosis rates rather than to the mortality model.

Removing the timing information (T1xR3) yielded macro AUROCs of 0.702 and 0.700 at two and five years, respectively, a decrement from M1 of 0.080, and an integrated CIL error of 0.00218. Using a single history query common to all conditions (R1) resulted in a smaller degradation in discrimination (macro AUROCs of 0.763 and 0.769 at two and five years, respectively, and a five-year concordance of 0.767) and the lowest integrated CIL error among the model variants (0.00159). Dropping the attained-age term (A1; macro AUROCs of 0.769 and 0.772) or the CRP knot adjustment (V1; 0.771 and 0.775) yielded a small reduction in discrimination but only a minor change in the raw IBS (0.01346 and 0.01345; Table 2a).

### Importance of prior diagnoses and baseline features

In a five-year risk Shapley decomposition with seven feature groups, prior diagnoses proved to be the most important, with a mean absolute contribution of 0.711 percentage points or 56% of the total (equal weighting of conditions). Age at recruitment was the next (0.199 percentage points; 19%), followed by body mass index (BMI; 0.150; 10%), with lesser contributions from Townsend deprivation (5%), CRP (4%), smoking (4%), and alcohol consumption (3%) (Fig. 4A). Prior diagnoses made no contribution for 30% of individual–condition pairs (no prior diagnoses), and smoking for 51% (never-smokers or no record), and prior diagnoses mostly increased predicted risk when the contribution was non-zero, whereas age and BMI both increased and decreased it (Fig. 4B). For the 15 illustrated conditions, prior diagnoses mainly increased risk for ischaemic heart diseases, osteoarthritis, and dermatitis and eczema, and smoking for chronic lower respiratory diseases (Fig. 4C). The feature group order was the same when all inputs were reset to their reference value one by one. Dropping prior diagnoses increased the mean five-year IPCW Brier error by 1.96 × 10⁻⁴, some four times the effect of BMI (0.52 × 10⁻⁴) or age at recruitment (0.51 × 10⁻⁴).

**Fig. 4.**
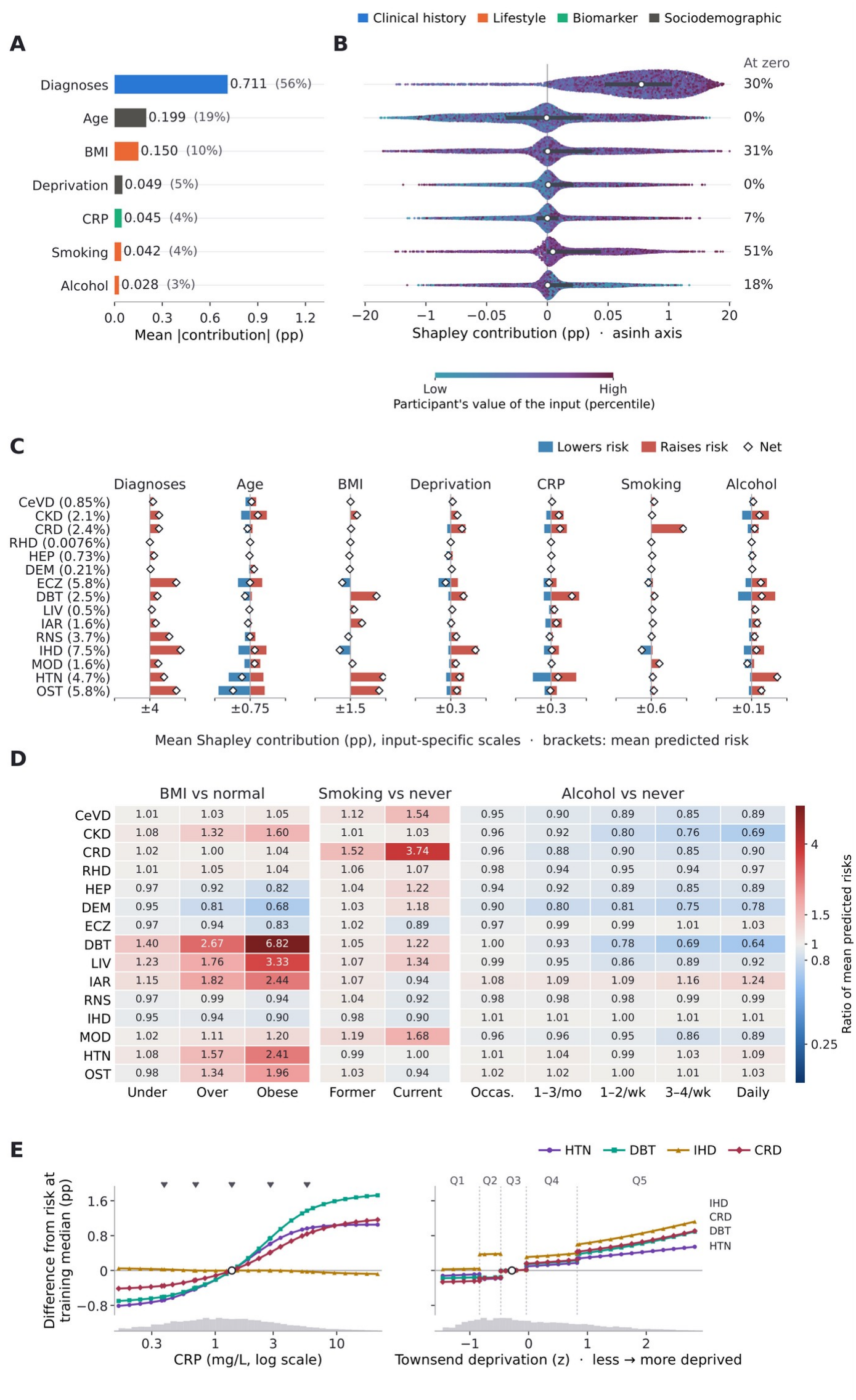
Input contributions to CRESCENT risk predictions. Effects of model inputs on predicted five-year risk of a first recorded diagnosis from cohort entry (6 to 66 months after recruitment), accounting for competing all-cause death, in eligible held-out test participants (n = 45,968). Contributions were calculated using exact group Shapley values across seven input groups and are reported in percentage points (pp), with sex and ethnicity held as recorded; reference values are described in Methods. (A) Mean absolute Shapley contribution for each input group, averaged within each condition and then equally across conditions; parentheses show the mean share of total attribution. (B) Shapley contributions for 11,600 sampled participant–condition combinations (up to 200 per condition; the same combinations in every row). Vertical spread reflects point density, colour indicates the participant’s input value as a percentile, and the bar and ring show the interquartile range and median of non-zero contributions. The right-hand column gives the percentage of eligible combinations with zero contribution (including participants with missing values). The x-axis uses an inverse hyperbolic sine scale with a linear width of 0.005 pp around zero. (C) Mean decreases (blue) and increases (red) in Shapley contributions for 15 illustrative conditions, with diamonds indicating the net mean. Horizontal scales differ by input, and parentheses next to condition labels show the mean predicted risk for each condition. (D) Ratio of mean predicted risks when setting all mapped records of a factor to the stated category versus normal BMI, never smoking, or never drinking within the same eligible participants; hatched cells indicate no eligible participants. (E) Difference in mean predicted risk (pp) when setting every measured CRP record (left) or observed Townsend score (right) to each value relative to the training-set median (open circle), among participants eligible for hypertensive diseases (HTN), diabetes (DBT), ischaemic heart diseases (IHD), and chronic lower respiratory diseases (CRD) (see Methods). Townsend scores carry their corresponding training-set quintiles, producing discontinuities at quintile boundaries (dashed lines). Triangles mark CRP spline knots, and grey bars show the test-cohort distribution. Estimates describe the fitted model and are not causal effects.

Moving age at recruitment to the training-set median (58.44 years) moved 452 of 82,763 pre-recruitment diagnosis records (0.55%) to under age 18, involving 433 participants (0.94%).

Holding all else equal, changing a single lifestyle factor to being obese versus normal BMI gave predicted five-year risk ratios of 6.82 for diabetes, 3.33 for liver disease and 2.41 for hypertensive diseases (Fig. 4D). Likewise, being a current versus a never smoker gave a predicted five-year risk ratio of 3.74 for chronic lower respiratory diseases. Some risk ratios were below 1: 0.90 for ischaemic heart diseases (both obese versus normal BMI and current versus never smoking) and 0.86 for liver disease (drinking once or twice a week versus never drinking). These risk ratios describe the estimated model and may be due to unobserved treatment, selection into the risk set and post-morbidity behaviour changes.

The relationship between predicted risk and CRP was non-linear (Fig. 4E). Increasing CRP from the median in the training data (1.37 mg/L) to 10 mg/L raised the mean predicted five-year diabetes risk by approximately 1.6 percentage points. Increasing CRP was associated with increased predicted risks of hypertensive diseases and chronic lower respiratory diseases, but these effects tended to plateau above about 6 mg/L, close to the highest interior knot. Predicted risk of ischaemic heart diseases was relatively insensitive to CRP. The model showed increasing risk of all four outcomes with increasing deprivation, with most of the increase occurring at quintile cut-offs.

### Diagnosis pairs, history and example cases

In general, the removal of a participant’s history of a disease reduced predicted five-year risk for that participant, for outcomes in the same or another International Classification of Diseases, Tenth Revision (ICD-10) chapter and in both women and men (Fig. 5A). For 145 disease–outcome combinations among the 15 highlighted conditions, predicted and IPCW-observed age- and sex-standardised risk ratios followed similar patterns (Spearman correlation 0.71, event-weighted Pearson correlation of log ratios 0.85, slope 0.76). An example of a strong relationship was diabetes followed by chronic kidney disease (Fig. 5B and Supplementary Note 3). Accumulated local effects indicate that for chronic kidney disease, osteoarthritis, mortality and hypertensive diseases the most striking changes in risk were with age at recruitment (Fig. 5C). Removing histories from any single historical period reduced risk estimates, including histories more than or equal to ten years before recruitment, and the geometric mean of these ratios was greater than one. For mortality, the ratio was smallest for the earliest period (Fig. 5D).

**Fig. 5.**
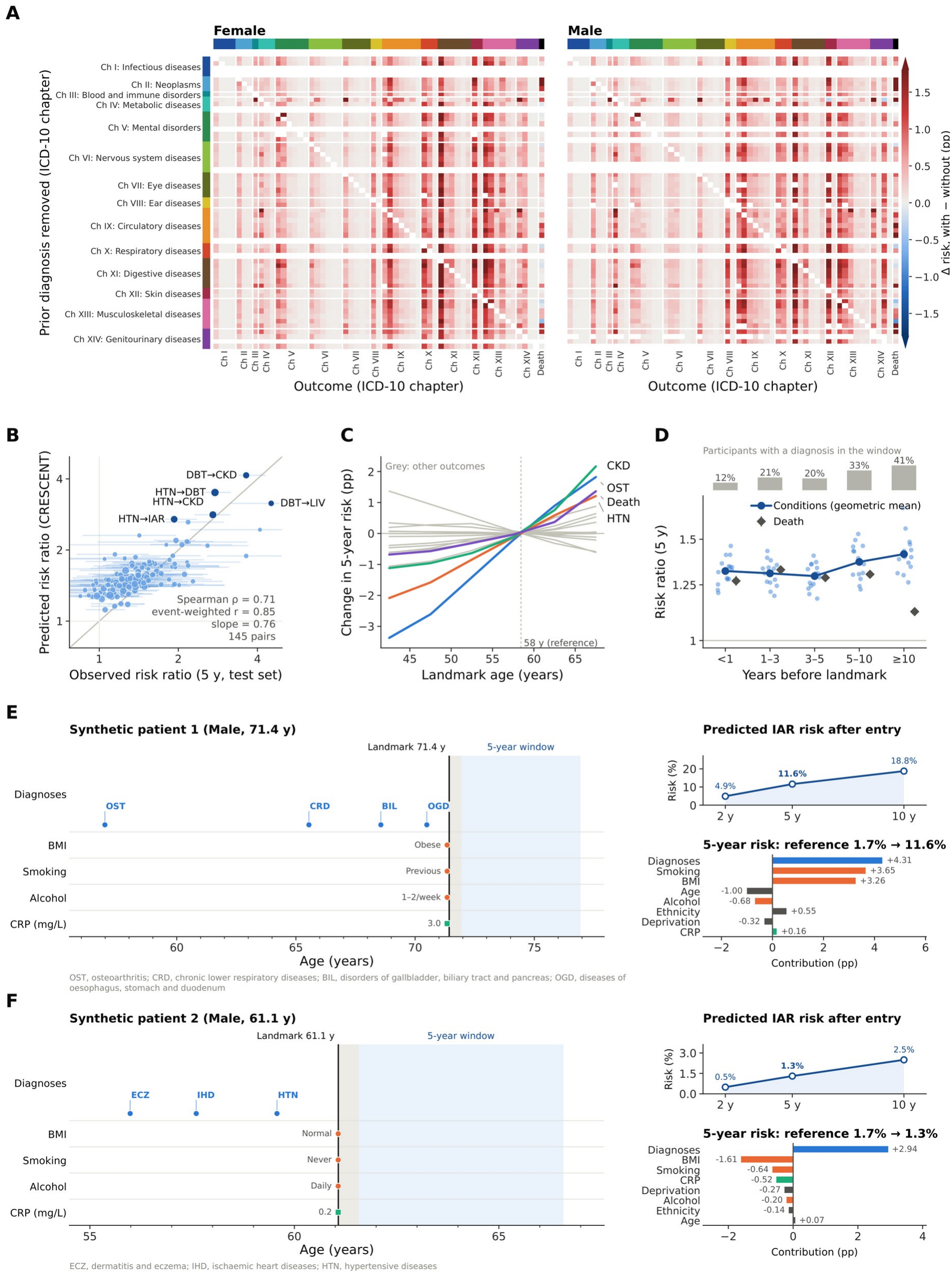
Population- and individual-level explanations of predicted risk. Five-year risks were calculated from cohort entry at 6 months after recruitment (6 to 66 months after recruitment). (A) Contribution of prior diagnoses to five-year risk, measured as the percentage-point difference between predictions with and without a recorded diagnosis among participants with that diagnosis, stratified by recorded sex. Rows (prior diagnosis removed) and columns (outcomes) are ordered by ICD-10 chapters I–XIV, with death in the final column and unreportable cells left blank. (B) Predicted versus IPCW-observed five-year risk ratios (age- and sex-standardised) across 145 eligible diagnosis–outcome pairs among 15 highlighted conditions. Horizontal bars show 95% confidence intervals from 200 participant-level bootstrap resamples, and the dashed line denotes equality. (C) Accumulated local effects (ALE) of landmark age, centred on the training-set median; coloured lines highlight the four outcomes with the widest range. (D) Five-year risk ratios comparing predictions with versus without recorded diagnoses in each pre-recruitment look-back window. Circles denote highlighted conditions, the solid line shows their geometric mean, diamonds denote death, and top bars show the percentage of participants with a recorded diagnosis in each window. (E, F) Timelines, predicted risks, and five-year absolute-risk Shapley decompositions for two illustrative synthetic participant profiles for predicting inflammatory polyarthropathies (IAR). Grey shading marks the six-month delayed-entry period, and blue shading marks the five-year prediction window. Abbreviations are defined in the figure or Supplementary Table S5. ALE, accumulated local effects; CRP, C-reactive protein; IAR, inflammatory polyarthropathies; ICD-10, International Classification of Diseases, Tenth Revision; IPCW, inverse probability of censoring weighting.

An example of two synthetic individuals for predicting inflammatory polyarthropathies is shown in Fig. 5E and F. For the high-risk profile, predicted risks are 4.9% at two years, 11.6% at five years, and 18.8% at ten years. The greatest contributions to this risk prediction relative to the reference five-year prediction of 1.7% are histories of disease (+4.31 percentage points), smoking (+3.65), and obesity (+3.26) (Fig. 5E). For the low-risk profile, predicted risks are 0.5%, 1.3%, and 2.5%. Although histories of disease (+2.84 percentage points) contribute to the predicted risk, the most negative contributions, including being of normal BMI (−1.61), are stronger (Fig. 5F).

### Training sample size and model capacity

In a scaling experiment, which only used development data (four training set fractions, four model sizes and five replicates, for a total of 80 runs), we found that for all four architectures, increasing training set size improved the outer-validation fit (Supplementary Note 2 and Supplementary Fig. S4). On average, doubling the training set size reduced the outer-validation negative log-likelihood by between 0.0016 and 0.0022. The results were similar when performing the analysis by excluding each replicate in turn, and the model had not reached a plateau at the full training set size.

The screening reference architecture (4.49 million parameters) had lower validation loss than both the XS (254,477 parameters) and the XL (11,806,369 parameters) architectures. Its validation loss was similar to that of the S (547,231 parameters) architecture. There is no compelling evidence that the benefit of increasing data varies with model size, and in the examined range it is clearer that increasing the number of people is more effective than increasing the number of parameters.

## Discussion

CRESCENT estimates the absolute risk of a first recorded primary-care diagnosis of each of 58 long-term conditions in individuals with no, one or multiple previously recorded LTCs. By combining condition-specific diagnosis rates with a shared patient-specific mortality rate, the model accounts for competing death without explicitly modelling every possible combination or ordering of conditions. Among participants from held-out UK Biobank assessment centres, CRESCENT and its locally pretrained version, CRESCENT-PT, achieved macro AUROCs of 0.78 at two and five years and a five-year competing-risk concordance of 0.77. CRESCENT had the best mean rank for five-year AUROC and concordance, CRESCENT-PT achieved the highest scaled integrated Brier skill, and penalised Cox regression had the lowest observed integrated grouped calibration error. The ablation analyses showed that the largest reductions in discrimination occurred when information on previous events or their timing was removed.

In paired comparisons across conditions, CRESCENT achieved significantly higher five-year AUROC, competing-risk concordance and scaled integrated Brier skill than all seven statistical, tree-based and neural comparators after adjustment for multiple testing (Fig. 2). Differences in discrimination were, however, modest. Five-year macro AUROCs ranged from 0.76 to 0.77 for these comparators, compared with 0.78 for CRESCENT. The neural comparators used autoregressive event prediction in a Delphi-2M adaptation^3^, time-to-event pretraining in MOTOR^9^, diagnosis-history summaries in a SurvTRACE adaptation^12^ and recurrent condition-specific attention in a Dynamic-DeepHit adaptation^11^. CRESCENT had a higher two-year AUROC than the Delphi-2M adaptation for 45 of the 58 conditions (Fig. 3H).

Local pretraining had little effect on discrimination or calibration. CRESCENT-PT improved the scaled integrated Brier skill from 2.4% to 2.5%, a difference that was statistically significant after adjustment for multiple testing but may be of limited clinical importance. A model using fixed Gemma 4 E4B representations of clinical history also performed competitively, achieving a scaled integrated Brier skill score of 2.3%. These findings suggest that, for this prediction task and cohort size, local pretraining offered limited additional benefit over supervised training.

Published evaluations of multi-outcome EHR models, including Delphi-2M, MOTOR and RisQ^10^, differ in their definitions of outcomes, prediction horizons and handling of death. We evaluated all nine implementations using common outcome definitions, risk sets and prediction horizons. The comparisons nevertheless reflect differences in architecture, input representation, training and adaptation to our prediction task. For Delphi-2M, for example, we computed cumulative incidence from diagnosis and mortality rates evaluated at successive ages, holding the clinical history at recruitment fixed. Predictions obtained by simulating trajectories of intervening diagnoses may differ.

For both penalised Cox regression and XGBoost, we fitted separate models for each of the 58 conditions and for death, using 639 features derived from baseline characteristics and the counts and timing of previous diagnoses. CRESCENT estimated all these rates within a single model. For the ten most common conditions, five-year AUROCs for CRESCENT and penalised Cox regression differed by at most 0.01 (Fig. 2B). This illustrates how competitive conventional regression can be when it incorporates informative summaries of longitudinal clinical history.

For several less common conditions, including endometriosis, multiple sclerosis and optic neuritis, and other spirochaetal infections, CRESCENT achieved higher five-year AUROCs than Cox and XGBoost (Fig. 2B). Other neural models also performed well for these outcomes. Sharing information across conditions may be particularly useful when few training events are available for an individual condition. However, the small numbers of test events for these conditions limit the precision of the comparisons.

Models can discriminate well even when absolute risks are systematically overestimated or underestimated^13,14^. Penalised Cox regression had the lowest observed integrated grouped calibration error (0.0016 versus 0.0019 for CRESCENT), although none of the paired calibration comparisons with CRESCENT was statistically significant after Holm adjustment (Fig. 2E). Calibration varied by condition, risk group and prediction horizon. For example, CRESCENT overestimated two-year incidence in the highest-risk groups for diabetes and chronic kidney disease (Fig. 3G). Calibration was generally poorer at longer horizons, and estimates were less precise in the oldest age groups, where fewer participants were available.

For malignant neoplasms, all nine models had relatively poor discrimination (five-year AUROC of 0.63–0.64; Fig. 2B). This may partly reflect the limited cancer-specific predictors available at baseline and the fact that many cancers are diagnosed in secondary care and may be recorded late or incompletely in primary care. For rarer events, even small absolute differences in predicted risk can represent a large fraction of the true incidence. Accordingly, the low macro areas under the precision–recall curve (0.018 and 0.043 at two and five years, respectively; Table 2c) should be interpreted in the context of underlying disease incidence. The clinical relevance of observed differences in predictive performance will depend on the outcome, prediction horizon and threshold for intervention.

Discrimination varied across conditions and prediction horizons (Fig. 3). The median female-minus-male difference in two-year AUROC was small (−0.004), although this summary may conceal differences for individual conditions. Further evaluation of discrimination and calibration across demographic groups and levels of prior morbidity is warranted. Ten-year estimates were particularly uncertain because no test participant was observed alive throughout the full ten-year follow-up period. The limited follow-up at this horizon restricts the interpretation of these estimates.

The ablation analyses suggest that information on previous events and their timing contributed more to discrimination than the use of separate history queries for each condition (Table 2). Removing event-history terms from the diagnosis rates reduced the five-year macro AUROC from 0.780 to 0.649, with little additional change when these terms were also removed from the mortality rate. Removing information on age at the time of previous events and the time elapsed since their recording reduced the AUROC to 0.700. Replacing condition-specific queries with a single shared query resulted in a smaller reduction, to 0.769. The shared-query model also achieved the lowest integrated absolute calibration-in-the-large error among the variants (0.00159 versus 0.00173 for CRESCENT), suggesting that the gain in discrimination from condition-specific queries did not extend to this measure of calibration. The event histories included previous diagnoses as well as baseline lifestyle and CRP records, and some variants differed in how shared patient information contributed to the diagnosis rates. These differences limit our ability to distinguish the contributions of individual model components.

Previous diagnoses accounted for the largest share of absolute Shapley attribution (56%), followed by age at recruitment (19%) and BMI (10%) (Fig. 4A). The increase in five-year Brier error from removing previous diagnoses was approximately four times as large as that from setting age or BMI to its reference value. Across the 145 eligible diagnosis pairs, predicted and observed age- and sex-standardised risk ratios were positively correlated (Spearman correlation 0.71, Fig. 5B). Removing previous diagnoses generally lowered predicted risks for the conditions examined, even when the diagnoses had been recorded at least ten years before recruitment (Fig. 5D). Together with the analyses restricting the available history (Supplementary Note 1), these findings suggest that older diagnoses retain prognostic information. Recorded history may reflect underlying morbidity, healthcare use and diagnostic activity^15,16^.

Changing the same input had different effects on predicted risks across conditions. For example, changing the recorded BMI category from normal to obese increased the mean predicted risks of diabetes and liver disease. Similarly, changing smoking status from never to current increased the predicted risk of chronic lower respiratory disease. Both changes, however, slightly lowered the predicted risk of ischaemic heart disease (Fig. 4D). These unexpected findings may reflect selection into the risk sets, unmeasured treatment or changes in behaviour following earlier diagnoses. The comparisons describe how the fitted model responds to changes in recorded inputs and cannot establish the causal effects of changes in behaviour.

Among the four conditions selected for illustration on the basis of the feature attribution analysis, the relationship between CRP concentration and predicted risk varied by condition (Fig. 4E). Predicted risk of diabetes increased with CRP concentration, whereas predicted risks of hypertension and chronic lower respiratory disease levelled off at higher concentrations. Predicted risk of ischaemic heart disease varied little with CRP. The shapes of these curves may partly reflect the piecewise-linear representation of CRP. Predicted risks generally increased with deprivation across all four conditions, with the largest differences occurring between deprivation quintiles, consistent with the inclusion of both the continuous Townsend score and deprivation quintiles in the model.

In the exploratory scaling experiments, validation negative log-likelihood decreased with increasing training sample size for all four architectures, up to the largest sample examined (Supplementary Note 2). Increasing network size had less consistent effects, with the largest network performing worse than some smaller networks. Within the range of architectures and training procedures examined, increasing the number of participants appeared more beneficial than increasing the size of the network.

This study had several strengths. Firstly, we used data from a large population-based cohort (n = 229,950) with linked primary-care and mortality data. Secondly, we validated our models in assessment centres that were not used during model development and had different levels of prior morbidity, including no recorded morbidity. Thirdly, we tested all nine models using the same definitions of events, risk sets and prediction timeframes, and by using equal weights we ensured that the most common conditions did not influence the aggregate comparisons. Finally, we used participant-level bootstrapping, multiple re-fits of model variants, and analyses that restricted the clinical history available to each participant to explore uncertainty and the impact of the historical information.

This study has a number of limitations. Adult primary-care diagnoses may be recorded long after disease onset, and the timing may depend on when patients seek care, screening patterns and coding practices^15–17^. We sought to minimise the influence of ongoing diagnostic investigations by fixing all predictor values at recruitment and delaying entry into the risk sets by six months. We did not include prescription history or account for subsequent changes in medication, lifestyle or clinical variables.

We excluded diagnoses recorded after the first malignant neoplasm, although follow-up continued. For non-malignant conditions, the predicted risks therefore refer to the first diagnosis recorded before both malignancy and death. CRESCENT predicts risk for each condition separately and does not predict multimorbidity patterns or transitions, the joint probability of future diagnoses, disease progression or recurrence. To estimate the competing risks for each condition, we assumed a shared participant-specific mortality hazard across all condition-specific risk sets, meaning that conditional on the model inputs, the mortality hazard does not vary according to which condition remains undiagnosed. We assumed independent censoring, with censoring distributions estimated in the training cohort applied to the held-out centres^18^.

Furthermore, the healthy-volunteer effect in UK Biobank^19^ and the predominantly White (94.9%) study population may limit the generalisability of our findings. Independent primary-care cohorts are therefore needed to evaluate the transportability of CRESCENT and determine whether recalibration is required. Practically, CRESCENT offers the advantage of generating individualised risk profiles across multiple conditions from a single model, regardless of the number of previously recorded conditions, which could help identify individuals at risk of a first long-term condition or of accumulating additional diagnoses. Future research should examine how performance changes when predictions are updated dynamically as new clinical data accrue, and whether multi-condition risk profiles add clinical utility beyond established single-disease prognostic scores^20^.

In conclusion, we have demonstrated that a single competing-risk neural model can estimate the absolute risks of a first recorded diagnosis across 58 long-term conditions. Discrimination was similar to separately fitted penalised Cox models for common conditions and higher for several less common conditions, with the largest reductions in performance occurring when past events and their timing were removed. Scaling experiments indicated that increasing cohort sample size improved model fit more consistently than increasing parameter count, highlighting the value of large longitudinal primary-care datasets for multi-condition risk prediction.

## Methods

### Study design and data sources

The CRESCENT model was developed and evaluated using linked records from UK Biobank^21,22^. This retrospective cohort study used a single model to predict the absolute risk of a first recorded primary-care diagnosis before death for multiple long-term conditions (LTCs). Eligibility was defined separately for each outcome because individuals could be diagnosed with more than one condition during follow-up. The study cohort consisted of adults in UK Biobank with linked primary-care records, regardless of the number of previously diagnosed LTCs. The model was intended for research on multi-condition risk prediction and was not evaluated as a clinical decision tool.

UK Biobank recruited around 500,000 adults aged 40–69 years in England, Scotland and Wales between 2006 and 2010. Data collected at the recruitment assessments were linked to primary-care records and national mortality registers within the UK Biobank Research Analysis Platform. The assessment data included age, recorded sex, self-reported ethnicity, Townsend deprivation index, body mass index (BMI), smoking status, frequency of alcohol consumption and serum C-reactive protein (CRP) concentration.

Diagnosis histories and outcomes were identified from dated primary-care diagnosis codes, mainly from the gp_clinical table. The date of death from any cause was obtained from the national mortality registers. Primary-care data capture ended on 31 May 2016 in England, 31 March 2017 in Scotland and 31 August 2017 in Wales.

### Study population and allocation of assessment centres

A total of 229,950 UK Biobank participants with linked primary-care data were included. No minimum number of previously diagnosed conditions was required, and no participants were excluded because of missing predictors. No formal sample-size calculation was conducted for individual outcomes; the sample size was determined by the available cohort. Participants were allocated by UK Biobank assessment-centre identifier: 14 identifiers to training (161,020 participants), six to validation (22,962) and seven to testing (45,968). This allocation was kept constant throughout the study (Supplementary Table S1). Some assessment-centre identifiers refer to different study visits or facilities in the same area. The test cohort therefore provides an internal evaluation within UK Biobank, with separate centre identifiers for development and testing.

The training data were used to select the outcomes that met the minimum count and to define the event vocabulary, categories, imputation values and scaling parameters. These training-derived settings were applied unchanged to the validation and test data. The validation data were used to tune the model and to select the checkpoint. The test cohort was used for the final evaluation.

### Predictors, outcomes and start of follow-up

#### Definition of a first recorded diagnosis

We defined 60 prespecified LTCs using the harmonised Read version 2 and SNOMED CT code lists from the InflAIM programme^23^. The outcome date was the earliest eligible primary-care record of the condition from age 18 years onwards. Thus, an earlier diagnosis outside the available records or before adulthood may have gone unobserved. We fitted 58 outcomes that met the training threshold of at least 100 participants with the condition; hypoparathyroidism and Addison’s disease did not meet this threshold and were not modelled.

Death and the first record in either of two malignant-neoplasm categories (“Malignant neoplasms” and “Malignant neoplasms, stated or presumed to be primary, of lymphoid, haematopoietic and related tissue”) were treated as endpoints for later diagnosis records. Subsequent diagnoses were therefore excluded from the histories and from outcome ascertainment. Follow-up continued until death or the regional primary-care cut-off. For non-malignant outcomes, a case was therefore a first diagnosis recorded before death and before either malignant-neoplasm record.

#### Information available for prediction

For each participant, the predictor history was constructed at recruitment (month 0; labelled ‘Index’ in Fig. 1C). It included baseline characteristics and measurements, together with eligible diagnosis records dated up to that point. All predictors were fixed at recruitment. Baseline measurements taken at the recruitment assessment were dated to the recruitment date (Supplementary Table S1).

Prescriptions were not included, and predictions were not updated with changes in treatment, lifestyle or clinical measurements during follow-up.

The baseline profile included age, recorded sex, ethnicity and Townsend deprivation, represented both as a continuous score and by quintile. Missing continuous deprivation scores (343 participants, 0.1%) were imputed with the training median, and a missingness indicator was added. The continuous score was then standardised using the training mean and standard deviation. Missing values in categorical variables were assigned to a separate category. Supplementary Table S1 gives the distributions and missing counts by study group.

Diagnoses, BMI category, smoking status, alcohol intake and CRP were represented as dated events, each with age at recording. We retained multiple eligible entries where available. For CRP, a missing measurement was distinguished from a measured value of zero. Death registrations were used only to define outcomes and follow-up. Supplementary Table S2 distinguishes recorded diagnoses from the events prepared for prediction.

#### Eligibility and prediction horizons

To reduce the influence of diagnostic investigations already under way at recruitment and of delays in recording diagnoses^24^, predictors were assessed at recruitment and entry into follow-up was delayed by six months^25^. Participants entered the risk set for each condition at month 6 if they were alive, under observation and without a recorded diagnosis of that condition on or before entry. A diagnosis of that condition in the intervening six months excluded the participant from the risk set for that outcome but was not used as a predictor. For example, someone with diabetes at recruitment could still contribute to the analysis of subsequent kidney disease if eligible at month 6. The restriction for malignancy is described above.

We calculated risks over 1, 2, 5 and 10 years after entry, with horizons ending at months 18, 30, 66 and 126 after recruitment. The five-year risk, for example, is the probability of a first recorded diagnosis of the condition after month 6 and by month 66, before death, conditional on the recruitment predictors and eligibility at month 6. Death was treated as a competing event for each diagnosis. We did not choose thresholds for clinical action.

### CRESCENT model

CRESCENT is a Transformer model that encodes each participant’s history once. For each outcome, it can weight the same event differently according to what was recorded and how long ago. The model then shares information across outcomes to estimate a diagnosis rate for each outcome and a single mortality rate for the participant. These rates are converted into absolute risks (Fig. 1A,B and Supplementary Fig. S1).

#### Time scale and rates

We divided the 132 months from recruitment into 22 six-month intervals. Interval u covers (6u, 6(u+1)] months, for u = 0,…, 21. An event on an interval boundary was assigned to the interval ending on that date. Interval 0 covered the six months between recruitment and entry and contributed no exposure to training. We assumed that the monthly diagnosis and mortality rates were constant within each subsequent interval. For participant i, outcome k and interval u, we denote the diagnosis rate by *λ_iku_* and the mortality rate by μ*_iu_*; both can vary between intervals. Each diagnosis competes with death. Other diagnoses are not included in the sum of competing rates for a given outcome.

#### Encoding the participant’s history

Baseline characteristics were encoded as a numerical profile for each participant. Each event was represented by its identity, type, age at recording and, for measured CRP, its value. We then added the baseline representation to the representation of each event.

We retained up to 25 events per participant. For the 0.22% of participants with more than 25 events, we kept the most recent events but retained a CRP record if it would otherwise have been omitted. We then appended a summary token at recruitment, including for participants with no previous diagnosis records. A three-layer Transformer^26^ encoded each event in the context of the other events and produced a summary of the sequence. The encoder equations and network settings are given in “CRESCENT implementation details”.

#### Weighting previous events for each condition

For each target outcome, the model formed a query from the outcome identity, the baseline representation and the sequence summary. This query was used in cross-attention to weight the encoded events. In this way, the same previous diagnosis can be assigned different weights when predicting diabetes and kidney disease in the same participant.

The weights were also allowed to vary with elapsed time. The model learned a separate adjustment to each attention score based on the target outcome, event label, event type and time since recording. No common rate of decline over time was assumed. For attention head m, the normalised weight for event j and outcome k is

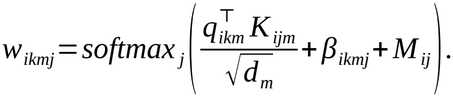

where *q_ikm_* and *K_ijm_* are the projected condition query and event key for participant i, dₘ is the key dimension, β*_ikmj_* is the learned time-dependent term and M*_ij_* masks padding positions. The weights sum to one across eligible sequence positions in each head. We evaluated the effect of changing the recorded inputs separately (see “Interpreting predictions from the selected CRESCENT model”).

### Sharing information across conditions

A gated self-attention layer updated each condition’s representation with information from the other conditions, with the gates controlling the contribution. We then predicted the log diagnosis rate as the sum of five terms (Fig. 1B),

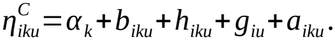

where αₖ is a condition-specific intercept, b*_iku_* represents the baseline profile, h*_iku_* the history after information sharing, g*_iu_* a contribution from the participant’s overall history, and a*_iku_* the attained-age term. In the reference model, g*_iu_* entered the log rate for each condition with a coefficient of one.

The log mortality rate was predicted from the baseline profile and the sequence summary. The same predicted mortality rate was used in every condition-specific calculation for the participant in that interval. This modelling assumption implies that, given the recruitment predictors, the mortality rate does not depend on which condition’s risk set the participant contributes to. We adopted it so that a single mortality model served all conditions and each death was counted once in training (see “Estimation and model training”). The conversion from log rates to monthly rates is described in “CRESCENT implementation details”.

### Calculating absolute risk

A first diagnosis can be recorded in an interval only if the participant reaches that interval alive and without a previous record of the condition. Let Λ*_iku_* = λ*_iku_* + μ*_iu_* be the combined rate of diagnosis or death for participant i and condition k in interval u, and let Δ = 6 months. Conditional on reaching the start of the interval, the probabilities of diagnosis first, death first, or neither event are

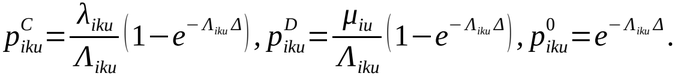

These probabilities sum to one. Cumulative incidence is the sum, over intervals, of the probability of a first diagnosis in each interval weighted by the probability of reaching that interval alive and without the diagnosis:

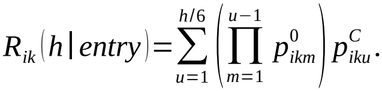

where h is the prediction horizon in months after entry. The empty product equals one. Starting the sum at u = 1 gives risks from month 6 for participants eligible at entry. Risks for different conditions need not sum to one because a participant can experience several outcomes.

### Estimation and model training

We trained the reference model from random initial weights. For each eligible participant and condition, follow-up ran from entry to the earliest of diagnosis, death, end of observation or month 132. Fractional months were retained in the last interval, and the exclusion of diagnosis records after a malignant neoplasm is described above. If a diagnosis and death occurred on the same date, we counted the diagnosis.

Let T*_ik_* be the end of follow-up in months from recruitment for participant i and condition k. The exposure in interval u, with lower limit l*_u_* and upper limit r*_u_*, was e*_iku_* = max{0, min(T*_ik_*, r*_u_*) − max(l*_u_*, 6)}. Let δ*_iku_* equal one if the first eligible diagnosis occurred in that interval and zero otherwise. The negative log-likelihood contribution for this participant and condition was

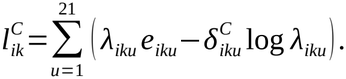

We averaged these contributions over eligible participant–condition pairs to obtain L_C. For mortality, L_D was the average of the analogous terms over eligible participants, using mortality follow-up, so that each death was counted once rather than once for every condition. The training objective was the weighted sum

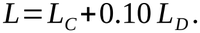

The mortality weight of 0.10 was chosen during preliminary development using the validation set.

We did not oversample or reweight rare outcomes, or use a ranking loss. We selected the model by the validation value of this objective. The reference model had 1,194,593 trainable parameters. For the primary run (seed 42), we trained for 25,000 steps and selected the weights at step 15,000 (validation loss 0.153281). The optimisation settings are given in “CRESCENT implementation details”.

### CRESCENT implementation details

#### Event encoding

We used 128-dimensional vectors throughout the history encoder. Learned categorical embeddings and a multilayer perceptron (MLP) for continuous baseline inputs gave the participant profile *s_i_*. For event *j*, let *v_i j_* denote the label, *r_i j_* the event type, *a_i j_* age at recording in months, *x_i j_* the numeric value and *m_i j_* its availability indicator. With recruitment age *t_i_*_0_ in months, eligible events satisfy *a_i j_ ≤ t_i_*_0_. We initialised the event vector as

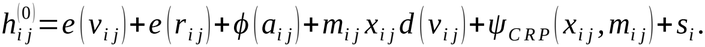

The first two terms are label and type embeddings. The function *ϕ* is a sinusoidal age encoding. The two numeric terms were active only for measured CRP. The vector *d* ( *v_i j_*) projects concentration linearly. The adjustment *ψ_C R P_* linearly interpolates between trainable vectors at the 0th, 10th, 25th, 50th, 75th, 90th and 100th training percentiles. We initialised these vectors at zero and held the adjustment constant beyond the outer knots. Missing CRP contributed neither numeric term. BMI, smoking and alcohol were categorical, including an unavailable category. All predictors were fixed at recruitment. Baseline measurements taken at the recruitment assessment were dated to the recruitment date; Supplementary Table S1 gives the number of participants with such a record.

We appended a classification token (CLS) at recruitment age. A three-layer pre-normalisation Transformer encoded the padded input, using a mask *M_i_*, 16 attention heads, feed-forward width 512, GELU activations and dropout 0.20. Its outputs were contextual event vectors *Z_i_* and the CLS summary *c_i_*.

### Reading the history for each outcome

For condition *k*, we combined a learned embedding *e_k_^C^* with transformations of the baseline and sequence summaries,

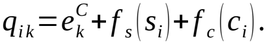

Each query attended to keys and values from *Z_i_* in 16 heads. For head *m*, the additive temporal term was

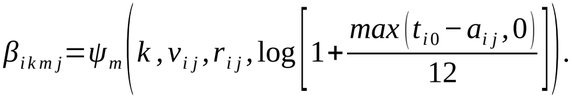

The network formed three 16-dimensional vectors. The first represented the target condition, the second summed event-label and event-type embeddings, and the third encoded log-transformed elapsed years through a two-layer MLP of width 16. We concatenated these vectors and their three pairwise elementwise products. Layer normalisation, GELU and a linear projection mapped the resulting 96 values to one bias per head. The final layer started at zero. A scaled hyperbolic tangent bounded each bias between −6 and 6. The mask excluded padding.

With *B_ik_* collecting these biases, the history representation was

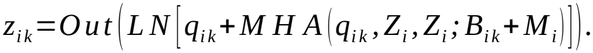

MHA denotes multi-head attention and LN denotes layer normalisation. The output block applied layer normalisation, dropout, a linear transformation, GELU and layer normalisation in sequence.

### Diagnosis and mortality rates

We concatenated each *z_ik_* with *s_i_*, projected to 128 dimensions and applied 16-head self-attention across conditions. The attention and feed-forward gates started at zero. The five terms in the diagnosis log rate in main Fig. 1B were specified as follows.

We initialised the intercept *α_k_* at log ( *N_k_* / *E_k_*), where *N_k_* counts post-entry training diagnoses and *E_k_* is the corresponding person-time in months.

A two-layer MLP with hidden width 64 mapped the baseline profile and condition embedding to the 22 interval terms *b_iku_*.

A parallel MLP of the same width mapped the history representation after cross-condition attention to *h_iku_*.

A network with hidden width 64, no dropout and a zero-initialised output layer mapped *c_i_* to the shared term *g_iu_*.

For *a_iku_*, we evaluated four learned basis functions at attained age at the interval midpoint, expressed in decades from age 60. We took their inner product with a sex- and condition-specific vector initialised at zero.

A separate two-layer MLP with hidden width 128 mapped the baseline profile and sequence summary to a mortality term *d_iu_*. We added a trainable intercept initialised from the training death rate, giving 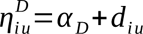. We trained all components jointly. To obtain monthly rates, we applied the same transformation to both log rates,

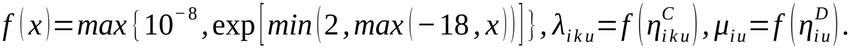

### Optimisation

We used AdamW^27^ with batches of 256, a base learning rate of 1.2 *×* 10*^−^* ^4^, 1,000 linear warm-up steps and cosine decay to 5% of the base rate over the 25,000-step schedule. Weight decay was 0.05 except for scalar and one-dimensional parameters. We used dropout 0.20 in the encoder and rate networks except where specified, clipped the global gradient norm at 1.0 and randomly masked 10% of non-CLS events during training.

Every 1,000 steps we assessed validation loss using an exponential moving average of the weights (decay 0.999). We updated the selected checkpoint for a loss improvement of at least 10*^−^* ^4^. We set random seeds in Python, Polars, NumPy and PyTorch. The software included Python 3.11.4, Polars 1.37.1 and PyTorch 2.6.0 with CUDA 12.4, run on the UK Biobank Research Analysis Platform (instance type mem2_ssd2_gpu4_x48: four NVIDIA A10G GPUs, 48 vCPUs and 192 GiB memory).

The temporal network used dropout 0.10. Its bounded bias was 6 tanh(β_0_/6), where β_0_ is the unbounded linear projection. We initialised the baseline condition embeddings, final temporal and shared projections, interaction gates, age loadings and CRP knot adjustments at zero (Supplementary Fig. S1).

### Comparator models

We compared CRESCENT with eight comparator models. All were fitted using the same centre allocation, predictor cut-off, risk-set definitions and prediction horizons as CRESCENT. Supplementary Table S3 summarises how they differed in representing patient history and estimating risk. We briefly describe the implementations below; names in parentheses are the labels used in Figure 2. Training details are given in “Comparator implementation details”.

### Penalised Cox regression (Cox)

We fitted separate ridge-penalised cause-specific Cox models^28^ for each condition and for death. The 639 predictors included baseline characteristics, diagnosis counts and time since previous diagnoses. We used the complete eligible history without the 25-event limit, and chose the penalty for each outcome to maximise validation concordance. Breslow baseline hazard increments from the training data were aggregated over six-month intervals, and the diagnosis and mortality hazards were combined to estimate cumulative incidence.

### Gradient-boosted trees (XGBoost)

We fitted separate gradient-boosted tree models for each condition and for death^29^, using the same 639 predictors as the Cox models. The models were trained on the Cox partial likelihood, and cumulative incidence was calculated using training-derived Breslow baseline hazards. Model selection is described in “Comparator implementation details”.

### Adaptation of Dynamic-DeepHit (DDH)

We adapted DeepHit and Dynamic-DeepHit^11,30^ to the study outcomes. A recurrent network processed up to 25 dated events alongside baseline characteristics. Condition-specific attention weighted the previous events. Separate outputs estimated diagnosis rates and a shared mortality rate. We trained the model using the weighted objective described above.

### Adaptation of SurvTRACE (Survtrace)

We adapted SurvTRACE^12^ to use baseline characteristics, prior diagnosis indicators and recency summaries. A Transformer processed these features as an unordered set and produced condition-specific diagnosis rates and a shared mortality rate. We trained it using the objective described above without propensity weighting or auxiliary losses.

### Adaptation of Delphi-2M (Delphi-2M)

We trained an autoregressive Transformer from random initial weights, following Delphi-2M^3^, to predict the next event and the time to that event. To estimate absolute risks from a fixed history, we queried the model at successive six-month intervals to obtain diagnosis and mortality rates. We then calculated the cumulative incidence of each condition from month 6 using the same competing-risk calculation as CRESCENT, without recalibration. Unlike the original generative model, this adaptation does not average over simulated trajectories of intervening diagnoses. Implementation details are given in “Comparator implementation details”.

### Locally pretrained MOTOR (Motor)

We implemented the time-to-event pretraining approach of MOTOR^9^ using only the training participants. The resulting sequence encoder was transferred to the study task and trained jointly with a new network for the interval-specific diagnosis and mortality rates. We did not use externally trained MOTOR weights.

### Pretrained text representations (Gemma)

We converted each participant’s dated events and recruitment age into chronological text. We used Gemma 4 E4B^31^ to obtain numerical representations of the events and of the participant at recruitment. We kept the Gemma weights fixed and trained the projection layers and the CRESCENT rate model.

### Locally pretrained CRESCENT (CRESCENT-PT)

We pretrained CRESCENT using histories truncated at successive dates in the training data. At each date, the pretraining task was to predict the time to the first subsequent diagnosis or death, with other events providing context. These weights were then used to initialise CRESCENT for the same fixed-recruitment prediction task as the reference model.

### Comparator implementation details

#### Statistical and tree models

For each penalised Cox outcome, we selected the ridge penalty from 0.01, 0.1, 1 and 10 by Harrell concordance in the validation set. XGBoost used histogram-based trees. For outcomes with at least 20 validation events we compared default and regularised settings with 40 configurations proposed by the Optuna tree-structured Parzen estimator. We chose the number of boosting iterations (up to 10,000) by validation partial negative log-likelihood and the configuration by validation Harrell concordance. We used regularised defaults for outcomes with fewer validation events.

#### Neural comparators

##### Dynamic-DeepHit adaptation (DDH)

A unidirectional gated recurrent unit encoded event identity and type, sinusoidal age, numeric CRP and availability indicators. The network used additive temporal attention, condition-specific history attention and a shared mortality output. We trained for 50,000 steps using the weighted objective described in “Estimation and model training” and selected the checkpoint by validation loss.

##### SurvTRACE adaptation (Survtrace)

A three-block bidirectional feature Transformer with 764,263 parameters produced log rates for 22 intervals. We used the clipped rate transformation and trained for 50,000 steps, selecting the checkpoint by validation loss.

##### Delphi-2M adaptation (Delphi-2M)

The causal Transformer had 12 pre-normalisation layers, 12 heads, width 120 and tied token embeddings. The feed-forward layers had a width of 480, and sequences were limited to 96 tokens. It received chronological events, ages and baseline characteristics. We trained from random initial weights for 50,000 AdamW steps, combining next-event cross-entropy with an exponential waiting-time loss. Padding represented event-free observation up to censoring. For prediction, we retained each participant’s recruitment history and appended a single no-event query token one day after the start of each six-month interval, without adding observed or simulated later diagnoses. We exponentiated the output logits for each target condition and death, converted the resulting daily rates to monthly rates and combined them with the competing-risk calculation described in “Calculating absolute risk”, starting at month 6. We did not recalibrate the resulting risks. This adaptation therefore estimates risks from a fixed history and does not average over simulated trajectories of intervening diagnoses.

##### Locally pretrained MOTOR (Motor)

We transferred the locally pretrained six-block causal Transformer (width 768, rotary age encoding). We fitted the encoder and a new 22-interval output network, initialising diagnosis and mortality intercepts from training data. We selected the checkpoint by validation loss over up to 50,000 steps.

##### Pretrained text representations (Gemma)

We stored half-precision final-layer states (width 2,560) for each event and at recruitment. Learned linear projections reduced these vectors to 128 dimensions. Keeping the Gemma weights fixed, we used AdamW and the objective described in “Estimation and model training” to fit these projections and the CRESCENT rate network, retaining unit coefficients for the shared participant term. We selected weights by validation loss.

##### Locally pretrained CRESCENT (CRESCENT-PT)

We used successive cut points in each training history to learn from the time to a subsequent diagnosis or death. We transferred the pretrained weights to the fixed-recruitment task. “Comparator models” and Supplementary Table S3 distinguish this local pretraining from the frozen external Gemma representation.

### Evaluation and statistical analysis

#### Outcomes and censoring

We considered each outcome in turn and calculated test statistics restricted to the test sample of participants eligible at month 6. An incident case was defined as having a first diagnosis at or before the specified time horizon. That is, if the patient died on the same day that they were first diagnosed with the outcome, we considered them a case for the purposes of the specified time horizon.

If the patient was diagnosed after the specified time horizon, then they were not a case for the specified time horizon. If the patient died before the specified time horizon without having the specified outcome, then they were a non-case for the specified time horizon. If the patient was alive at the specified time horizon and under observation, then they were also considered a non-case for that time horizon.

If the patient was observed for a period shorter than the specified time horizon and without either of these two events occurring, then their case status at that time horizon was unknown. To account for incomplete follow-up, we applied the inverse probability of censoring weighting (IPCW)^18^ method. For each outcome, we estimated the Kaplan–Meier curve for remaining under administrative observation in the training data and applied these same curves to the test data.

Then we used the Kaplan–Meier survival probability immediately prior to the time point of interest to weight observations, with the probability bounded below at 0.01 to limit extreme weights. IPCW assumes that censoring due to administrative reasons is independent of the event time and covariates within a risk set. It also assumes that the estimated Kaplan–Meier curves from the training data are applicable to the centres in the test data.

#### Conditions included in the comparisons

We only included conditions in our comparisons if we had at least ten observed cases in the test sample at the specified time horizon. We excluded HIV disease from these summaries, because the date of the first primary care record might differ from the date of the specialist diagnosis. However, HIV was still included as an outcome to be predicted in the models and part of the predictors.

At one year, 45 of the 58 conditions we fitted met the inclusion criteria. Thirteen conditions did not have ten cases, including HIV, which had <10 cases. At two, five and ten years, 55 conditions met the inclusion criteria. Eating disorders and chronic rheumatic heart diseases both had fewer than ten cases at these time horizons, while HIV had 14, 23 and 27 cases respectively. We included all 58 conditions in Fig. 3H for descriptive purposes, and all conditions with at least ten two-year events in Fig. 3I; we summarised the conditions included in each analysis in Supplementary Table S4.

#### Discrimination

We assessed the ability of each model to correctly rank participants by risk at primary time horizons of two and five years from cohort entry, and in secondary analyses at one and ten years. At each time horizon, we calculated the inverse probability of censoring weighted (IPCW) cumulative/dynamic AUROC for competing risks^32^ using the aforementioned definitions of cases and non-cases. Additionally, we calculated the IPCW competing-risk concordance index for cumulative incidence at five years using the methods of Wolbers et al.^33^, which ranks subjects by predicted five-year cumulative incidence.

#### Prediction error

The Brier score is the mean squared error between the predicted probability and the observed outcome. We calculated the inverse probability of censoring weighted (IPCW) Horvitz–Thompson estimator and the IPCW negative Bernoulli log-likelihood (NBLL) using the trapezoidal rule at six-month intervals from cohort entry to five years (months 6–66 from recruitment) and then divided by 60 months. For each outcome, to account for differences in incidence rates we compared each model against a benchmark model that calculated the Aalen–Johansen cumulative incidence of the outcome for the training cohort and used this same value for all test patients in the risk set.

This benchmark model was evaluated with the same weights and time grid as the fitted models. For each outcome, the scaled integrated Brier score (IBS) skill was

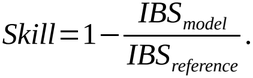

A skill score of zero indicates that the models had the same integrated error, and a positive skill score indicates a proportional reduction in error relative to the benchmark. We scaled skill scores by outcome and then averaged across all outcomes.

The skill score is reported as a percentage in Figure 2D, and as a proportion in Table 2c, while Table 2a reports the unscaled IBS.

#### Calibration

We compared predicted probabilities to the observed cumulative incidence, estimated using the Aalen–Johansen method^7,34^. For each outcome, time horizon and reporting stratum, we stratified participants into up to ten risk groups by predicted risk and calculated the absolute difference between the average predicted risk and the observed cumulative incidence for each risk group. Grouped calibration error (GCE) is the risk-group size-weighted average of these differences, while E90 is the 90th percentile of these differences.

Absolute calibration-in-the-large (CIL) error is the absolute difference between the average predicted risk and the observed cumulative incidence over the whole risk set. The absolute calibration-in-the-large error may be misleading, because overprediction in one risk group may cancel underprediction in another.

Figure 2E shows the grouped calibration error integrated over the six-month time grid from cohort entry to five years and labelled ‘integrated calibration error’. For the component analyses (Table 2a) we reported the absolute calibration-in-the-large error integrated over the same time grid. Smaller values indicate better calibration. We report both these measures because a model may be perfectly calibrated in aggregate but poorly calibrated in subgroups.

#### Comparing models and estimating uncertainty

For each metric and time horizon, we calculated the simple average across evaluable conditions for all models (a macro-average, with equal weights for each condition). The results for ten conditions with common prevalence and ten with rare prevalence are displayed alongside the macro-averages in Figure 2. We also calculated the rank of each model within each condition (assigning a rank averaged over tied values), and averaged the ranks over conditions. For each of the five metrics shown in Figure 2, we used two-sided Wilcoxon signed-rank tests paired by condition to compare CRESCENT to each of the eight alternative methods, with the Holm correction of the eight comparisons within each metric.

Because participants could contribute to several conditions, condition-specific performance estimates may be correlated. We therefore interpret the paired comparisons alongside the magnitude of the observed differences and the participant-level bootstrap confidence intervals. We used 200 bootstrap resamplings of the test subjects to obtain 95% confidence intervals (using the 2.5th and 97.5th percentile cut-off points), retaining all results for each resampled subject. These confidence intervals reflect sampling of test subjects for the selected models and training-derived censoring distributions but do not account for the uncertainty associated with refitting the model or from sampling different centres. The tests are for comparisons of models across conditions, while the confidence intervals are for the sampling of test subjects.

#### Exploration of heterogeneity of results by subgroups and time horizons

We explored the heterogeneity of results by condition, recorded sex, age and prediction horizon (Fig. 3). For sex- and five-year recruitment-age specific subgroups (with at least ten subjects at risk), we calculated the mean predicted and mean observed two-year incidence. For each horizon, we calculated unweighted sex-specific AUROCs and ROC curves for subjects with observed outcome status. The difference between female and male two-year AUROCs was summarised as the median across conditions.

We also performed exploratory, ten-year comparisons, limited by the short duration of follow-up in primary care. These analyses were descriptive and not used to determine decision thresholds. Figure 3H compares the two-year AUROC for the Delphi-2M adaptation and Figure 3I relates calibration error to the number of recorded diagnoses. Figure 3H includes sparse outcomes to illustrate the range of results; Figure 3I is restricted to conditions with at least ten two-year events.

### Sensitivity to the extent of history available, size of training sample, and model architecture

We assessed the sensitivity of the results to restricting the information provided to the fitted model, recomputing predictions without re-evaluating eligibility or refitting the model (Supplementary Note 1 and Supplementary Fig. S3). For subjects with at least four different prior diagnoses, we compared predictions derived from the 0, 1, 2, 3 or 4 most recent different diagnoses while retaining other events and covariates. For a more extensive assessment of the effect of history, we compared predictions based on the preceding 1, 3, 5, 10 or 20 years before recruitment (subject to the usual 25-event limit) to those derived from the full available history. We assessed these effects for the 52 conditions with at least 20 five-year cases using the IPCW AUROC at two and five years, the five-year truncated concordance index and the absolute CIL error integrated from 12 to 60 months post-entry, based on 400 paired subject bootstrap samples.

To evaluate the sensitivity to scaling, we crossed four fractions of the training sample with four different architectures, each in five repetitions (80 runs), using only the development set (see Supplementary Note 2 for details of inner and outer validation stages). The architecture compared was different from the final CRESCENT model.

#### Training sample size and model capacity

The models had 254,477 (XS), 547,231 (S), 4,492,905 (REF) and 11,806,369 (XL) parameters. REF was the reference for this exploratory experiment. The final model in the nine-model comparison had 1,194,593 parameters. We compared loss on a common outer validation sample (Supplementary Note 2 and Supplementary Fig. S4).

### Interpreting predictions from the selected CRESCENT model

Using the selected CRESCENT model, we evaluated the predictions of the five-year risk of each of the 58 conditions included in the test risk set (Figs. 4 and 5). We assessed the change in risk of each outcome associated with the change in specified model inputs with eligibility held constant. These comparisons are characteristics of the fitted model, conditional on the selected reference values; they are not estimates of causal effects, which would require a different study design.

#### Quantifying the contributions of prior diagnoses and baseline covariates

The variables were grouped into prior diagnosis, age at recruitment, body mass index (BMI), smoking history, alcohol consumption, C-reactive protein (CRP) concentration, and Townsend deprivation.

Sex and ethnicity were held fixed. The reference values were: all records of prior diagnoses removed; the age at recruitment fixed at the median value in the training data (58.44 years), with the age of events adjusted to maintain the time since diagnosis; a normal BMI, a never-smoker and drinking once or twice a week for the variables of BMI, smoking and alcohol; a CRP concentration fixed at the median value in the training data (1.37 mg/L); and the continuous Townsend score fixed at the median value in the training data (the standardised value −0.284), but holding fixed the recorded quintile for the variable. The date of each record and the number of records were retained for the variables of BMI, smoking and alcohol.

Missing values remained missing.

We computed risk for each participant-condition combination across all 2⁷ = 128 combinations of observed and reference settings, attributing the difference between the observed-input prediction and the all-reference prediction to each of the seven feature groups using exact Shapley values^35,36^. This implies that each feature Shapley value is the average effect of the feature group across all possible orders in which the observed inputs are restored and therefore is expressed in the same units as the prediction, here percentage points of five-year risk, and adds up to the overall prediction difference between observation and reference scenarios. We report average absolute feature attributions and their proportions within a given risk subset with equal weighting of conditions (Figure 4A), details of all attributions for 200 randomly selected participants per condition (11,600 participant-condition combinations) in Figure 4B, as well as mean positive, negative and net feature attributions of fifteen example conditions in Figure 4C.

In addition, we reported the impact on the IPCW Brier score of setting each feature group to its reference value in isolation, averaged over conditions with equal weights. As an alternative approach, we analysed the impact of lifestyle on risk (Fig. 4D) by considering only at-risk participants with information on the relevant feature, assigning each category in turn to all records of the feature, while fixing all other features, and then averaging the resulting predicted risks across the same set of participants. For this analysis, we used normal BMI, lifetime non-smoking and lifetime non-drinking as reference categories (note that this is a different reference category for alcohol compared with the seven-group Shapley analysis above).

In addition, we analysed the impact of measured CRP or deprivation for four example conditions, chosen due to their prominent attribution in the feature attribution analysis (Fig. 4E), across a grid of measured CRP values or observed deprivation values, expressed as a difference from the model’s prediction based on the training-data median value in percentage points. The continuous deprivation score and its quintile were updated simultaneously in the latter analysis, and the continuous deprivation value (rather than the deprivation quintile) contributes to the deprivation feature attribution in the seven-feature analysis.

#### Previous diagnoses, recruitment age and timing

Previous diagnoses: For each prior condition, we considered all at-risk participants with a record of the condition, and computed the change in predicted risk after removing all records of the condition. The mean difference in five-year risk by sex and ICD-10 chapter (I–XIV), including the change in predicted mortality, is reported in Figure 5A. For the 15 highlighted conditions, we then compared risk in participants with vs. without a record of the condition by computing the predicted and IPCW-observed five-year relative risks, for all diagnosis–outcome pairs with at least ten outcome events in the condition group, adjusted to a common five-year age group and sex distribution of participants in the condition group. The resulting relative risks were compared across pairs using the Spearman correlation, event-weighted Pearson correlation and slope on the log scale (Fig. 5B and Supplementary Note 3).

Recruitment age: The accumulated local effect of recruitment age was calculated in five-year groups^37^, by changing the recruitment and past age of each record of the at-risk population to the respective boundaries of the five-year age group and computing the mean difference in predictions across the groups, with the resulting curve centred on the training-data median age (Fig. 5C).

Timing: We compared the impact on risk of records of conditions in different time periods before recruitment (less than 1 year, 1 to less than 3, 3 to less than 5, 5 to less than 10 or at least 10 years) by considering all at-risk participants with a record of a condition in the respective time window. The relative risks with vs. without records in that time window, averaged geometrically over the highlighted outcomes, and the corresponding mortality ratios are reported in Figure 5D.

#### Illustrative patient profiles

Two synthetic patient profiles were created, one with higher vs. lower predicted risk for inflammatory polyarthropathies, both with at least three previous diagnoses and with information on BMI, smoking, alcohol consumption and CRP. We predicted two-, five- and ten-year risk and decomposed the five-year prediction for each profile for all 2⁸ = 256 combinations of eight feature groups (Fig. 5E,F). Ethnicity was added to the seven groups described above.

For the synthetic profiles, unavailable values for ethnicity and deprivation served as reference values for those features and sex was kept constant.

### Model component contribution

To quantify the effects of event history, timing, attention, and some predictors, we compared six variants of the reference model (M1). Each model variant was trained three times with different random seeds (42, 101 and 202) on the same data split, using the same loss function, schedule of optimiser steps and validation procedure.

V1 specified CRP as a linear projection only with the seven-knot spline fixed to 0. A1 excluded a direct attained-age term in the diagnosis rate equations, but retained information on age at recruitment and follow-up. P1 removed the condition-specific history term and the patient-shared term from the diagnosis rate equations but retained baseline factors; the death rate equation retained the event history. P2 excluded the event history from the death rate equations and only specified baseline factors and time-interval information in both outcome equations. R1 used a single query shared across conditions and no target-specific term in the temporal attention module; event-specific, type-specific and recency terms in the temporal attention module were retained, as well as the condition-specific outputs. T1xR3 excluded age encodings for the history of the events and excluded time elapsed in the attention bias module; variables on age at recruitment and attained age were included. The coefficient on the patient-shared term was fixed to 1 in all conditions for M1. For V1, A1, R1 and T1xR3, a condition-specific coefficient was estimated; for P1 and P2, it was not specified. Comparisons therefore reflect all differences between the fitted configurations.

The metrics were computed for each condition, averaged over the conditions common to and evaluable across all configurations, then averaged over the seeds. 95% percentile intervals were computed using 200 paired bootstrap samples of the test participants with the fitted models fixed. Different eligibility criteria for the component analyses were used compared with Figure 2 (Supplementary Table S4). All 58 conditions were used for computing two- and five-year IPCW Brier scores and five-year integrated Brier, NBLL and absolute CIL errors (Table 2a,b). For discrimination analysis, we used the set of conditions that were common to and evaluable across all configurations and seeds, giving 46 conditions for two-year AUROC and 56 conditions for five-year AUROC and concordance. A summary of the variability across the seeds, as well as the area under the precision–recall curve and the scaled IBS skill for M1 are presented in Table 2c.

Comparisons of changes are made against M1, in the current experiment. The different sets of conditions in use compared with the main comparison make it difficult to make direct comparisons.

### Ethics and reporting

UK Biobank received approval from the North West – Haydock Research Ethics Committee (21/NW/0157) and all participants gave written informed consent. This study was conducted using de-identified information provided by UK Biobank (application number 303849) without contacting study participants. The InflAIM definitions of clinical conditions and lists of codes were developed by clinical experts, patient representatives and lay members of the public^23^. The TRIPOD+AI reporting guidelines^38^ were used for reporting; the associated checklist is provided with the manuscript for indications of relevant sections. The study was not registered.

A large language model (ChatGPT, OpenAI) was used solely for structural editing and language polishing of the manuscript text; all authors reviewed, verified and take full responsibility for the final text.

## Code availability

All data preparation, model training and evaluation were performed within the UK Biobank Research Analysis Platform on a mem2_ssd2_gpu4_x48 instance (four NVIDIA A10G GPUs, 48 vCPUs and 192 GiB memory). The model, comparator, evaluation and figure code is on GitHub (https://github.com/Inflaim-Study/crescent) and also archived on Zenodo (version 1.0.1, doi:10.5281/zenodo.24497210).

## Data availability

UK Biobank data are available to approved researchers and cannot be redistributed. The InflAIM harmonised list of clinical condition codes is openly available^23^.

## Acknowledgements

This research has been conducted using the UK Biobank Resource under Application Number 303849. This work uses data provided by patients and collected by the NHS as part of their care and support. We thank the UK Biobank participants and the study team. The work was supported by the National Institute for Health and Care Research (NIHR) through grant NIHR205461 for the InflAIM programme. The funder had no role in study design, data analysis, interpretation or the decision to publish. The views expressed are those of the authors and not necessarily those of the NIHR or the Department of Health and Social Care.

## Author contributions

D.S.A., T.Z. and M.H.A. conceived the model architecture, performed data preparation, model training and statistical analyses, and wrote the original draft. M.K., O.R.O., S.S.P., A.L., A.W., E.K., C.F., and A.J.M. contributed to study design, methodological and clinical interpretation, and critical revision of the manuscript. All authors read and approved the final manuscript.

## Supplementary information

The online Supplementary Material contains Supplementary Notes 1–3 (controlled history-sensitivity analyses; training-cohort size and model capacity; cause-specific Cox comparisons for lifestyle and diagnosis-pair contrasts), Supplementary Figs. S1–S4 (detailed CRESCENT architecture; hyperparameter screening and seed stability; diagnosis availability and temporal look-back sensitivity; training-cohort size and model capacity), Supplementary Tables S1–S5 (cohort characteristics by model-development partition; target-condition diagnosis history and predictor-event stream by partition; what each model used to estimate risk; populations and outcome sets used for evaluation; the 60 prespecified long-term conditions and figure abbreviations) and Supplementary References. The completed TRIPOD+AI checklist is provided as a separate file.

