## Supplementary Information for "CRESCENT estimates condition specific risks of first recorded long term conditions"

### Supplementary material for CRESCENT

Estimating the absolute risk of a first recorded primary-care diagnosis across 58 long-term conditions

Supplementary Notes 1–3 present additional analyses, followed by Supplementary Figs. S1–S4, Supplementary Tables S1–S5 and Supplementary References. Implementation details of CRESCENT and the comparator models are given in the Methods of the main text.

### Supplementary Notes

#### *Supplementary Note 1. How much history was available?*

We examined restricting the number of previous diagnoses and restricting the temporal look-back period in separate inference-time analyses without refitting CRESCENT or altering month-6 eligibility (Methods of the main text, “Sensitivity to the extent of history available, size of training sample, and model architecture”; Supplementary Fig. S3). The first analysis included the 7,333 test participants with at least four distinct previous diagnoses, varying the number of most recent distinct diagnoses supplied to the fitted model from zero to four. Discrimination improved most when supplying the most recent diagnosis, with smaller gains from additional diagnoses, whereas absolute calibration-in-the-large error continued to fall across all four added diagnoses (Supplementary Fig. S3A, C).

The second analysis varied the pre-recruitment look-back window (1, 3, 5, 10 or 20 years) across the full held-out test cohort of 45,968 participants for the 52 outcomes with at least 20 five-year cases. Two- and five-year IPCW AUROC and five-year competing-risk concordance increased progressively as the look-back window widened, while absolute calibration-in-the-large error decreased steadily and approached full-history performance at 10 to 20 years of look-back (Supplementary Fig. S3B, D). Because restricting the look-back period affected all dated event types, changes in performance reflect the combined restriction of historical records rather than the number of previous diagnoses alone.

#### *Supplementary Note 2. Training-cohort size and model capacity*

We compared four model sizes at 12.5%, 25%, 50% and 100% of the available training sample. Parameter counts are listed in the Methods of the main text (“Training sample size and model capacity”). We used five paired replicates for each combination, giving 80 runs. We applied the settings selected in the hyperparameter screen (Supplementary Fig. S2) without retuning each architecture. We selected checkpoints in the inner validation sample and evaluated them in a common outer validation sample. We did not use the test cohort.

For the reference architecture at the largest sample size, runs with the three original screening seeds reproduced the checkpoint epochs and inner validation negative log-likelihoods (NLLs) from screening. At those checkpoints, outer validation NLL was approximately 0.099–0.101 lower than inner validation NLL.

Outer validation loss fell with increasing sample size for all four architectures. The estimated mean reduction per doubling was 0.002231 for REF (descriptive 95% replicate-bootstrap interval 0.001551–0.002902), 0.001929 for S (0.001584–0.002527), 0.001783 for XS (0.001634–0.001923) and 0.001576 for XL (0.001400–0.001696). The direction of the association was unchanged when we omitted each replicate in turn.

Loss did not decrease consistently with model size. In the additive analysis, estimated differences in loss relative to REF were 0.000431 for S (−0.000629 to 0.001336), 0.001278 for XS (0.000599 to 0.001830) and 0.001260 for XL (0.000434 to 0.002087). Positive values indicate higher loss than REF. The Akaike information criterion was −1081.01 for the additive model and −1080.46 when we included an interaction between architecture and sample size. The Bayesian information criterion favoured the additive model. With five replicates, the degree to which the sample-size association differed across architectures remained uncertain.

At the largest sample size, the standard deviation of outer validation loss was 0.002818 for S and 0.002667 for REF. For the remaining combinations it ranged from 0.000239 to 0.000910. Replicates at the largest sample size used the same participants. Their variation therefore includes differences in initialisation and stochastic optimisation. These findings apply to the training procedure examined.

##### ***Supplementary Note 3. Cause-specific Cox analyses of alcohol and diagnosis pairs***

We fitted a separate cause-specific Cox model for liver disease in the training cohort, adjusting for age and sex[1]. We classified participants by their latest eligible alcohol record and began follow-up at month 6. The hazard ratio for drinking once or twice a week compared with never drinking was 0.61 (95% CI 0.50–0.74). For CRESCENT, we assigned each of these categories in turn to the same 45,636 eligible test participants with a recorded alcohol history. The ratio of mean predicted five-year risks was 0.863. The Cox estimate compares hazards between observed groups. The CRESCENT contrast compares cumulative incidence under two changes to the model input. Neither estimates the effect of changing alcohol intake.

For selected diagnosis pairs, we also fitted age- and sex-adjusted cause-specific Cox models in the training sample, starting follow-up at month 6. These models compare participants with and without a recorded previous diagnosis. In main Fig. 5A, we instead removed records from the histories of participants who had that diagnosis. Main Fig. 5B compares standardised risk ratios between groups. These analyses answer different questions.

### Supplementary Figures

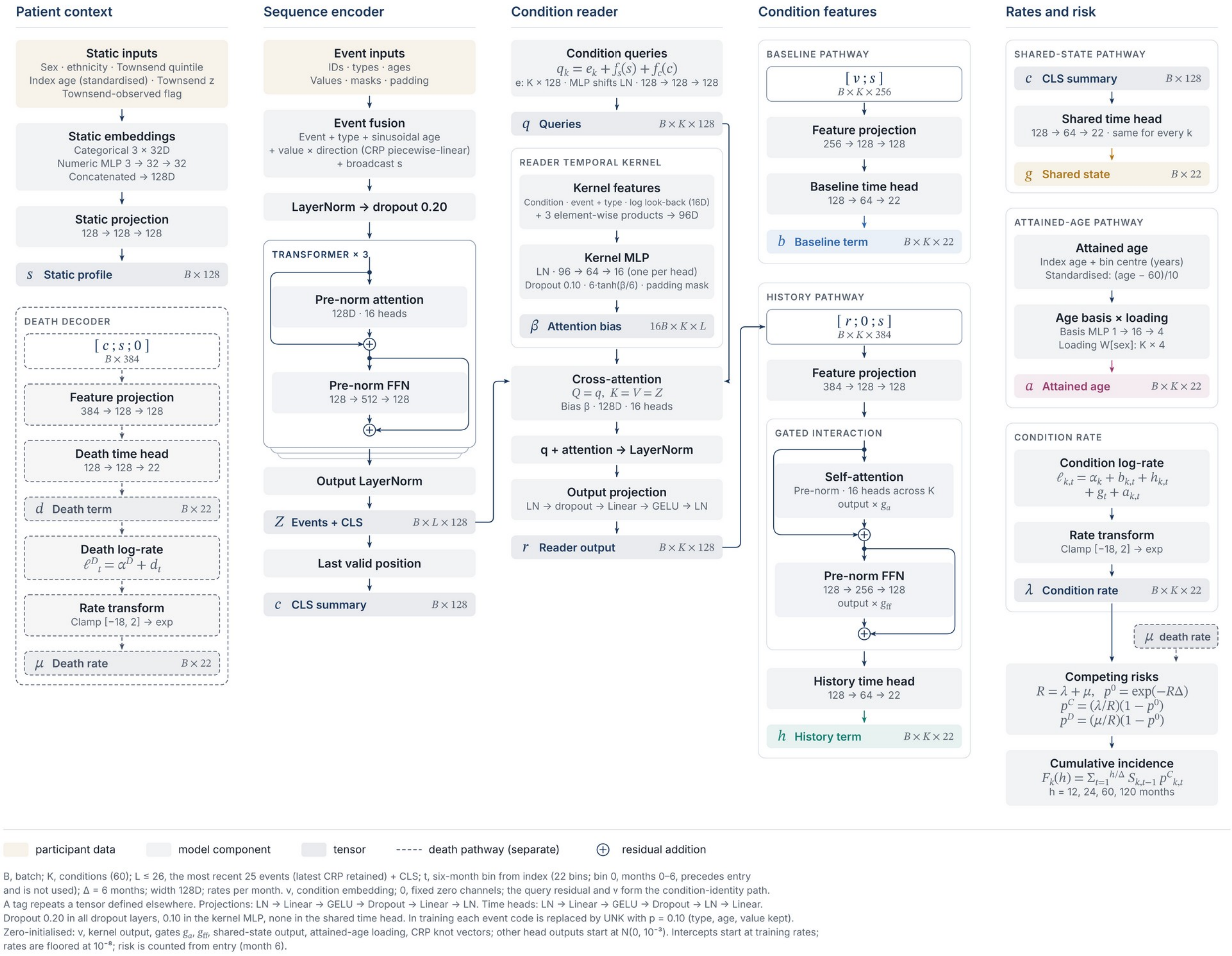



**Supplementary Fig. S1 | CRESCENT architecture.** The baseline encoder combines age, sex, ethnicity and Townsend deprivation into the participant profile s. The event encoder adds this profile to representations of event identity, type, age and value. Three Transformer blocks yield the sequence Z and summary c. Each condition query combines a condition embedding with projections of s and c. The temporal adjustment depends on condition, event and elapsed time. The equations are given in the Methods of the main text (“CRESCENT implementation details”).

The baseline and history branches produce separate contributions to each diagnosis rate. The history branch shares information across conditions through gated attention. The shared time contribution enters each condition with unit weight in the reference model. The attained-age contribution depends on age at the interval midpoint, sex and condition. The mortality network uses c and s. Channels marked zero are fixed at zero. The model transforms log rates to monthly rates before calculating cumulative incidence from month 6. In the diagram, r corresponds to the condition-reader output $z_{ik}$, and the condition and death log-rate symbols correspond to $\eta_{iku}^{c}$ and $\eta_{iu}^{D}$ in the Methods of the main text (“CRESCENT implementation details”).

B denotes batch size, L the sequence length (up to 25 events plus one summary token) and K the number of condition outputs. The diagram illustrates the 60-condition framework; the fitted model had 58 outputs for diagnoses. Interval 0 precedes entry. CLS, classification token; CRP, C-reactive protein; FFN, feed-forward network; LN, layer normalisation; MLP, multilayer perceptron.

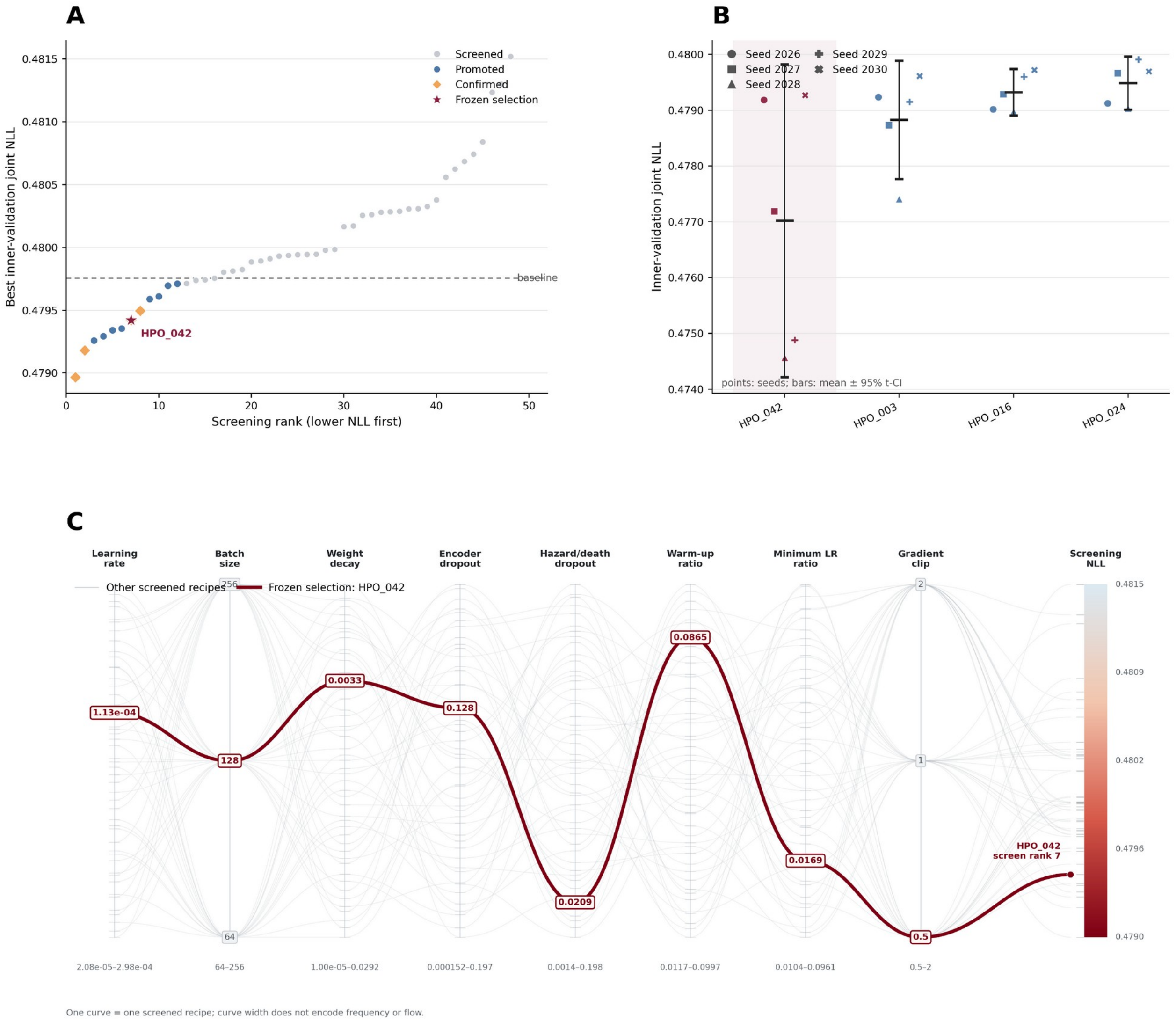


**Supplementary Fig. S2 | Hyperparameter screening for the model-size experiment.** (A) Best inner-validation loss by screening rank and stage; the dashed line marks the baseline. (B) Four configurations evaluated with five confirmation seeds; points show individual runs and bars show means with 95% t-intervals. (C) Parallel-coordinates view in which each line represents one configuration; the highlighted configuration (HPO_042) ranked seventh in screening and was selected after confirmation. These are screening settings; the Methods of the main text (“CRESCENT implementation details”) report the settings of the final prediction model.

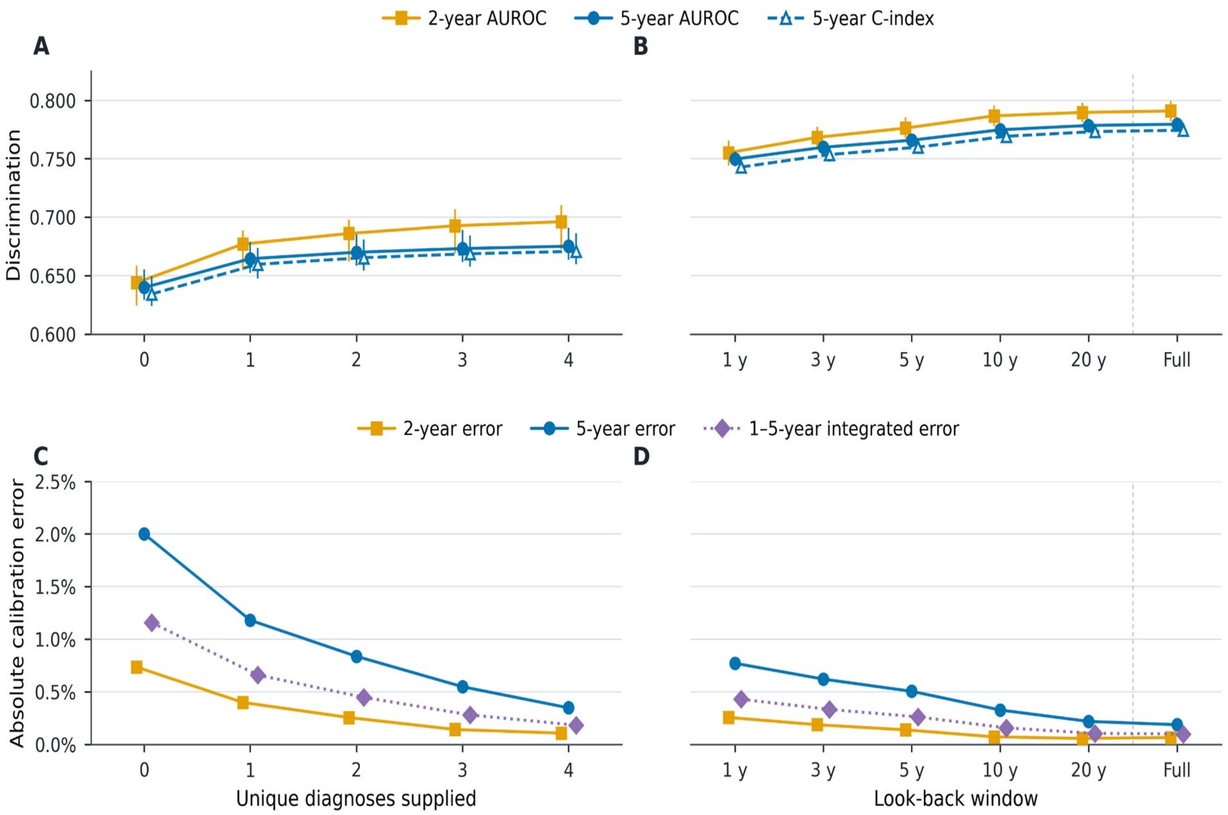


**Supplementary Fig. S3 | Restricting clinical history without refitting CRESCENT.** (A, C) We retained zero to four of the most recent distinct diagnoses in test participants with at least four ($n = 7{,}333$), keeping all other inputs and outcome eligibility fixed. (B, D) We restricted every pre-recruitment event type to the indicated period before recruitment across the full test cohort ($n = 45{,}968$); Full denotes the available history subject to the model’s 25-event sequence limit. Panels A and B show IPCW AUROC at two and five years and five-year competing-risk concordance. Panels C and D show absolute calibration-in-the-large error at two and five years and the integrated error from one to five years across 52 outcomes with at least 20 five-year cases. Bars show 95% percentile intervals from 400 participant-level bootstrap resamples paired across settings.

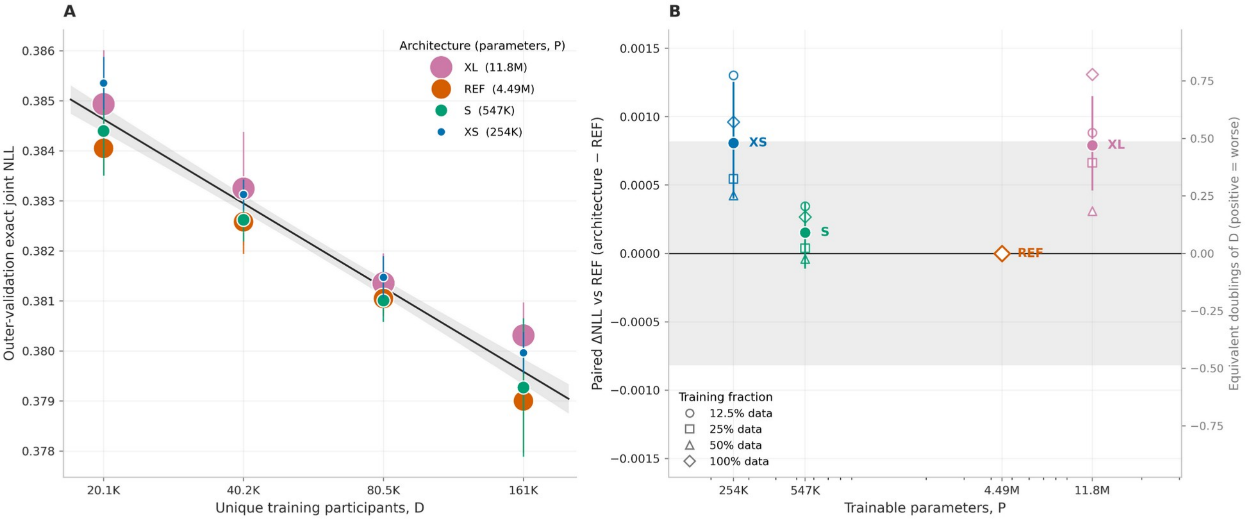


**Supplementary Fig. S4 | Training sample size and model capacity.** We fitted four architectures at four sample fractions with five paired replicates per combination (80 runs). (A) Mean outer-validation exact joint negative log-likelihood (NLL) with 95% t-intervals. (B) Paired differences from the screening reference architecture (REF) at the same sample fraction; negative values favour the alternative architecture, and the secondary axis expresses differences in units of training-sample doublings. The test cohort did not contribute to these analyses (Supplementary Note 2).

### Supplementary Tables

#### *Supplementary Table S1. Participant characteristics, follow-up and centre identifiers by study group*

| Characteristic | Train (N = 161,020) | Validation (N = 22,962) | Test (N = 45,968) |
| --- | --- | --- | --- |
| ***Participants*** | | | |
| Participants, N | 161,020 | 22,962 | 45,968 |
| ***Characteristics recorded at recruitment*** | | | |
| Age at recruitment, years, mean (SD) | 57.1 (8.0) | 57.0 (8.3) | 56.3 (8.0) |
| Age at recruitment not available, n (%) | 0 (0.0%) | 0 (0.0%) | 0 (0.0%) |
| Sex, n (%) | | | |
| Female | 87,859 (54.6%) | 12,537 (54.6%) | 25,304 (55.0%) |
| Male | 73,161 (45.4%) | 10,425 (45.4%) | 20,664 (45.0%) |
| Unknown / not available | 0 (0.0%) | 0 (0.0%) | 0 (0.0%) |
| Ethnicity, n (%) | | | |
| White | 155,433 (96.5%) | 20,925 (91.1%) | 41,861 (91.1%) |
| Mixed | 242 (0.2%) | 63 (0.3%) | 127 (0.3%) |
| Asian or Asian British | 2,078 (1.3%) | 750 (3.3%) | 2,207 (4.8%) |
| Black or Black British | 1,424 (0.9%) | 746 (3.2%) | 736 (1.6%) |
| Chinese | 345 (0.2%) | 87 (0.4%) | 166 (0.4%) |
| Other ethnic group | 902 (0.6%) | 214 (0.9%) | 567 (1.2%) |
| Unknown / not available | 596 (0.4%) | 177 (0.8%) | 304 (0.7%) |
| Townsend deprivation index among participants with recorded values, median [IQR] | −2.3 [−3.7, 0.3] | −1.9 [−3.6, 0.8] | −1.6 [−3.4, 0.9] |
| Townsend deprivation index not observed, n (%) | 231 (0.1%) | 34 (0.1%) | 78 (0.2%) |
| ***Baseline lifestyle and clinical predictors*** | | | |
| BMI category, n (%) | | | |
| Underweight | 752 (0.5%) | 110 (0.5%) | 262 (0.6%) |
| Normal weight | 48,877 (30.4%) | 7,134 (31.1%) | 16,485 (35.9%) |
| Overweight | 69,057 (42.9%) | 9,434 (41.1%) | 18,866 (41.0%) |
| Obese | 41,480 (25.8%) | 6,089 (26.5%) | 9,999 (21.8%) |
| Not available | 854 (0.5%) | 195 (0.8%) | 356 (0.8%) |
| Smoking status, n (%) | | | |
| Never | 87,162 (54.1%) | 12,277 (53.5%) | 26,230 (57.1%) |
| Previous | 55,907 (34.7%) | 7,965 (34.7%) | 15,029 (32.7%) |
| Current | 17,216 (10.7%) | 2,522 (11.0%) | 4,430 (9.6%) |
| Not available | 735 (0.5%) | 198 (0.9%) | 279 (0.6%) |
| Alcohol intake frequency, n (%) | | | |
| Daily or almost daily | 30,629 (19.0%) | 4,521 (19.7%) | 9,999 (21.8%) |
| Three or four times a week | 37,327 (23.2%) | 4,733 (20.6%) | 10,806 (23.5%) |
| Once or twice a week | 43,476 (27.0%) | 5,779 (25.2%) | 11,096 (24.1%) |
| One to three times a month | 18,226 (11.3%) | 2,668 (11.6%) | 5,017 (10.9%) |
| Special occasions only | 18,306 (11.4%) | 2,989 (13.0%) | 4,917 (10.7%) |
| Never | 12,770 (7.9%) | 2,152 (9.4%) | 3,962 (8.6%) |
| Not available | 286 (0.2%) | 120 (0.5%) | 171 (0.4%) |

| Characteristic | Train (N = 161,020) | Validation (N = 22,962) | Test (N = 45,968) |
| --- | --- | --- | --- |
| C-reactive protein, mg/L (capped at 10), median [IQR] | 1.37 [0.69, 2.85] | 1.37 [0.66, 2.84] | 1.21 [0.60, 2.53] |
| C-reactive protein not available, n (%) | 9,502 (5.9%) | 1,790 (7.8%) | 2,853 (6.2%) |
| At least one baseline predictor event, n (%) | 160,935 (99.9%) | 22,943 (99.9%) | 45,929 (99.9%) |
| At least one baseline assessment record dated to recruitment, n (%) | 81,147 (50.4%) | 11,060 (48.2%) | 18,074 (39.3%) |
| ***Adult diagnosis history at recruitment*** | | | |
| Adult diagnoses at or before recruitment, median [IQR] | 2 [0, 3] | 1 [0, 3] | 1 [0, 3] |
| Adult diagnosis burden (all adult diagnosis tokens), n (%) | | | |
| 0 | 41,109 (25.5%) | 6,853 (29.8%) | 13,164 (28.6%) |
| 1 | 38,125 (23.7%) | 4,981 (21.7%) | 11,416 (24.8%) |
| 2 | 30,550 (19.0%) | 4,127 (18.0%) | 8,458 (18.4%) |
| 3 or more | 51,236 (31.8%) | 7,001 (30.5%) | 12,930 (28.1%) |
| Neither an observed adult diagnosis nor a baseline predictor event, n (%) | 23 (<0.1%) | <10 (<0.1%) | <10 (<0.1%) |
| ***Follow-up and outcomes from recruitment*** | | | |
| Potential follow-up, years, reverse Kaplan–Meier median (95% CI) | 7.6 (7.6, 7.6) | 6.5 (6.5, 6.5) | 7.5 (7.5, 7.5) |
| Observed follow-up in years, capped at 120 months, median [IQR] | 7.5 [6.9, 8.3] | 6.5 [6.1, 6.9] | 7.5 [6.8, 8.9] |
| At least 36 months of follow-up, n (%) | 159,873 (99.3%) | 22,804 (99.3%) | 45,758 (99.5%) |
| At least 72 months of follow-up, n (%) | 153,471 (95.3%) | 19,088 (83.1%) | 44,217 (96.2%) |
| All-cause death within 120 months, n (%) | 4,819 (3.0%) | 519 (2.3%) | 985 (2.1%) |
| At least one incident target condition after the six-month lead period and within 126 months of recruitment, n (%) | 98,264 (61.0%) | 12,133 (52.8%) | 26,576 (57.8%) |
| ***Assessment-centre composition*** | | | |

| Characteristic | Train (N = 161,020) | Validation (N = 22,962) | Test (N = 45,968) |
| --- | --- | --- | --- |
| Participants by centre, n (% of partition) | Leeds (11010): 30,223 (18.8%)<br>Nottingham (11013): 23,292 (14.5%)<br>Sheffield (11014): 18,443 (11.5%)<br>Cheadle (imaging) (11025): 18,141 (11.3%)<br>Cardiff (11003): 14,808 (9.2%)<br>Middlesbrough (11017): 14,389 (8.9%)<br>Glasgow (11004): 13,580 (8.4%)<br>Newcastle (11009): 10,939 (6.8%)<br>Bury (11008): 7,851 (4.9%)<br>Reading (imaging) (11026): 3,268 (2.0%)<br>Stoke (11006): 3,011 (1.9%)<br>Barts (11012): 1,976 (1.2%)<br>Oxford (11002): 642 (0.4%)<br>Wrexham (11023): 457 (0.3%) | Birmingham (11021): 10,467 (45.6%)<br>Bristol (11011): 6,525 (28.4%)<br>Croydon (11020): 2,829 (12.3%)<br>Liverpool (11016): 2,105 (9.2%)<br>Manchester (11001): 923 (4.0%)<br>Stockport (pilot) (10003): 113 (0.5%) | Hounslow (11018): 13,634 (29.7%)<br>Newcastle (imaging) (11027): 11,012 (24.0%)<br>Edinburgh (11005): 10,390 (22.6%)<br>Cheadle (revisit) (11024): 3,928 (8.5%)<br>Reading (11007): 3,085 (6.7%)<br>Swansea (11022): 2,152 (4.7%)<br>Bristol (imaging) (11028): 1,767 (3.8%) |

Entries are counts and percentages unless otherwise specified. Percentages use the number of participants in each study group. Baseline refers to recruitment. Descriptive diagnosis counts use the 60-condition framework. The model fitted 58 conditions. Each risk set excludes participants with a prior record of that condition by month 6. Centre labels follow the UK Biobank identifiers used for allocation. Some localities have more than one identifier. SD denotes standard deviation, IQR interquartile range, CI confidence interval and BMI body mass index.

***Supplementary Table S2. First recorded adult diagnoses and events prepared for prediction***

| Characteristic | Overall cohort (N = 229,950) | Train (N = 161,020) | Validation (N = 22,962) | Test (N = 45,968) |
| --- | --- | --- | --- | --- |
| Observed target-condition diagnosis history | | | | |
| All observed adult target-condition diagnoses, n | 725,447 | 524,361 | 66,649 | 134,437 |
| Classified as baseline, n (% of all diagnoses) | 447,285 (61.7%) | 321,088 (61.2%) | 43,434 (65.2%) | 82,763 (61.6%) |
| Recorded after recruitment, n (% of all diagnoses) | 278,162 (38.3%) | 203,273 (38.8%) | 23,215 (34.8%) | 51,674 (38.4%) |
| During the six-month lead period, n (% of post-recruitment diagnoses) | 20,542 (7.4%) | 14,954 (7.4%) | 1,964 (8.5%) | 3,624 (7.0%) |
| After the lead period and within 126 months of recruitment, n (% of post-recruitment diagnoses) | 257,516 (92.6%) | 188,245 (92.6%) | 21,236 (91.5%) | 48,035 (93.0%) |
| Beyond 126 months of recruitment or after the end of follow-up, n (% of post-recruitment diagnoses) | 104 (<0.1%) | 74 (<0.1%) | 15 (0.1%) | 15 (<0.1%) |
| Participants with ≥1 diagnosis on or before recruitment, n (%) | 168,270 (73.2%) | 119,502 (74.2%) | 16,044 (69.9%) | 32,724 (71.2%) |
| Participants with ≥1 diagnosis after recruitment, n (%) | 142,808 (62.1%) | 102,393 (63.6%) | 12,781 (55.7%) | 27,634 (60.1%) |
| Participants with diagnoses both on or before recruitment and after recruitment, n (%) | 114,448 (49.8%) | 82,609 (51.3%) | 10,245 (44.6%) | 21,594 (47.0%) |
| Participants with no observed target-condition diagnosis, n (%) | 33,320 (14.5%) | 21,734 (13.5%) | 4,382 (19.1%) | 7,204 (15.7%) |
| Prepared predictor-event stream | | | | |
| All analysis-eligible predictor-event records, n | 1,347,946 | | | |
| Diagnosis predictor events, n (derived by subtraction) | 445,485 | | | |
| Non-diagnosis predictor events, n (% of all predictor events) | 902,461 (67.0%) | | | |
| Participants with ≥1 eligible predictor event, n (%) | 229,763 (99.92%) | 160,906 (99.93%) | 22,931 (99.86%) | 45,926 (99.91%) |
| Participants with no eligible predictor event, n (%) | 187 (0.08%) | 114 (0.07%) | 31 (0.14%) | 42 (0.09%) |

The upper panel counts the first eligible adult record of each of 60 conditions for each participant. For these descriptive counts, the baseline category includes records up to one day after recruitment. The next interval ends at month 6. The longest prediction horizon ends at month 126. Percentages for the three subdivisions of post-recruitment diagnoses use all post-recruitment diagnoses as the denominator. The lower panel counts records prepared for prediction. These totals need not equal the first-diagnosis counts. Prepared predictor-event records are reported for the overall cohort only. The 168,270 participants with a diagnosis on or before recruitment count the 60 target conditions only, whereas the 168,824 in Table 1 and Supplementary Table S1 count all adult diagnosis tokens. The 229,763 participants with an eligible predictor event count participants with at least one prepared sequence token after preprocessing, whereas the 229,807 in Table 1 count participants with at least one baseline predictor record before sequence preparation.

##### ***Supplementary Table S3. What each model used to estimate risk***

All nine models were evaluated for the same condition-specific outcomes. The rows describe the implementations in this study. The names of published models identify the approaches we adapted. See the Methods of the main text (“CRESCENT model”, “Estimation and model training” and “Comparator models”) for references.

| Model | Representation of history | Estimation or training |
| --- | --- | --- |
| CRESCENT | Dated events, baseline profile and condition-specific temporal attention | Separate diagnosis rates and shared mortality rate. Trained from random weights. |
| CRESCENT-PT | Same representation as CRESCENT | Initialised by local pretraining on histories truncated at successive dates. |
| Penalised Cox (Cox) | 639 features including full-history counts and recency | Separate proportional hazards models for diagnoses and death. Ridge penalty chosen by outcome. |
| XGBoost | Same feature matrix as Cox | Boosted trees fitted by Cox partial likelihood for each outcome and death. |
| Dynamic-DeepHit adaptation (DDH) | Recurrent sequence encoder with attention over dated events | Diagnosis and mortality outputs fitted with the weighted loss described in the Methods of the main text (“Estimation and model training”). |
| SurvTRACE adaptation (Survtrace) | Unordered feature tokens, including previous diagnoses and recency summaries | Feature Transformer with the study rate outputs and weighted loss. |
| Delphi-2M adaptation (Delphi-2M) | Chronological sequence, event ages and baseline characteristics | Local autoregressive model for the next event and waiting time. |
| Locally pretrained MOTOR (Motor) | Locally pretrained sequence encoder | Joint fitting of the transferred encoder and new diagnosis and mortality outputs. |
| Pretrained text representations (Gemma) | Frozen representations of text histories and recruitment age | Trainable projections and CRESCENT rate network. |

CRESCENT used up to 25 events. The Cox and XGBoost summaries used the full eligible history. Comparisons therefore include differences in the amount and representation of historical information. The Gemma comparison shares the CRESCENT rate network.

##### ***Supplementary Table S4. Populations and outcome sets used for evaluation***

The cohort contained 229,950 participants. The primary test cohort contained 45,968. For each condition, the denominator was the subset eligible at month 6. The numbers below count conditions, not participants. Horizons are measured from entry.

| Analysis | Conditions | Eligibility and measure |
| --- | --- | --- |
| Outcome definition | 60 defined, 58 fitted | Training threshold of 100 participants. The descriptive tables use the 60-condition framework. |
| Primary reporting at one year | 45 | At least ten observed test events. HIV was below this threshold. |
| Primary reporting at two, five and ten years | 55 at each horizon | At least ten observed test events and exclusion of HIV from the primary comparison. Main Fig. 2 focuses on two and five years. |
| Main Fig. 3H | 58 | Descriptive two-year comparisons include outcomes omitted from the primary benchmark. |
| Main Fig. 3I | 56 | Conditions with at least ten observed two-year events (UK Biobank small-count rule); descriptive. |
| History restriction (Supplementary Fig. S3) | 52 | At least 20 five-year cases. Two history restrictions were evaluated separately with 400 paired bootstrap samples. |
| Prediction explanations | 58 for group attributions | Condition-specific test risk sets. Other panels use selected outcomes, recorded predictor values or exposure-specific subsets (Methods of the main text, “Interpreting predictions from the selected CRESCENT model”). |
| Component analysis, discrimination | 46 at two years, 56 at five years | Common evaluable outcomes across configurations. Five-year concordance also used 56 outcomes. |
| Component analysis, error measures | 58 | Two- and five-year Brier scores, integrated Brier and negative log-likelihood measures and absolute calibration-in-the-large error. |

The primary comparison and the component analyses used different sets of conditions. Main Fig. 2D expresses relative improvement in integrated Brier score as a percentage of reference error. Main Fig. 2E integrates group-level calibration error. The component analysis also reports unscaled Brier error and integrated absolute error in the overall mean risk. These measures are on different scales.

##### ***Supplementary Table S5. The 60 prespecified long-term conditions, their ICD-10 chapters and the abbreviations used in the figures***

| ICD-10 chapter | Abbreviation | Condition |
| --- | --- | --- |
| Ch I: Infectious diseases | TBC | Tuberculosis |
| | SPI | Other spirochaetal infections |
| | HEP | Chronic viral hepatitis |
| | HIV | HIV disease |
| Ch II: Neoplasms | NEO | Malignant neoplasms |
| | LYH | Malignant neoplasms, stated or presumed to be primary, of lymphoid, haematopoietic and related tissue |
| | ISN | In situ neoplasms |
| Ch III: Blood and immune disorders | IDA | Iron deficiency anaemia |
| Ch IV: Metabolic diseases | DBT | Diabetes |
| | THY | Disorders of thyroid gland |
| | HPO | Hypoparathyroidism |
| | HPR | Hyperparathyroidism |
| | ADI | Addison's disease |
| Ch V: Mental disorders | DEM | Dementia |
| | SUB | Drug or alcohol misuse |
| | SCZ | Schizophrenia |
| | MOD | Mood disorders |
| | NRS | Neurotic, stress-related and somatoform disorders |
| | EAT | Eating disorders |
| Ch VI: Nervous system diseases | PKN | Parkinson disease |
| | MSN | Multiple sclerosis (and optic neuritis) |
| | EPI | Epilepsy |
| | MIG | Migraine |
| | SLP | Sleep disorders |
| | PNS | Polyneuropathies and other disorders of the peripheral nervous system |
| Ch VII: Eye diseases | CAT | Cataract |
| | RTD | Retinal detachments and breaks |
| | MAC | Other retinal disorders (macular degeneration) |
| | GLA | Glaucoma |
| | VIS | Visual disturbances and blindness |
| Ch VIII: Ear diseases | MEN | Meniere disease |
| | HRL | Conductive and sensorineural hearing loss |
| Ch IX: Circulatory diseases | RHD | Chronic rheumatic heart diseases |
| | HTN | Hypertensive diseases |
| | IHD | Ischaemic heart diseases |
| | OHD | Other forms of heart disease |
| | CeVD | Cerebrovascular disease |
| | ART | Diseases of arteries, arterioles and capillaries |
| | VEN | Diseases of veins, lymphatic vessels and lymph nodes, not elsewhere classified |
| Ch X: Respiratory diseases | RNS | Rhinitis and Sinusitis |
| | CRD | Chronic lower respiratory diseases |
| | ILD | Other interstitial pulmonary diseases |
| Ch XI: Digestive diseases | OGD | Diseases of oesophagus, stomach and duodenum |
| | COL | Noninfective enteritis and colitis |
| | DIV | Diverticular disease of the intestine |
| | IBS | Irritable bowel syndrome |

| ICD-10 chapter | Abbreviation | Condition |
| --- | --- | --- |
| | LIV | Diseases of the liver |
| | BIL | Disorders of gallbladder, biliary tract and pancreas |
| Ch XII: Skin diseases | ECZ | Dermatitis and eczema |
| | PSO | Psoriasis |
| Ch XIII: Musculoskeletal diseases | IAR | Inflammatory polyarthropathies |
| | OST | Osteoarthritis |
| | CTD | Systemic connective tissue disorders |
| | ANK | Ankylosing spondylitis |
| | SPD | Spinal degenerative disease |
| | BON | Disorders of bone density and structure |
| Ch XIV: Genitourinary diseases | CKD | Chronic kidney disease |
| | PRS | Disorders of the prostate |
| | PID | Inflammatory diseases of the female pelvic organs |
| | END | Endometriosis |

Conditions are ordered by ICD-10 chapter, following the harmonised InflAIM code lists. Death, modelled as a competing event, has no abbreviation. Of the 60 conditions, 58 had at least 100 participants with the condition in the training set and were fitted.
